# Evaluating the Relationship Between Area-Level Digital Exclusion Risk and Digital Primary Care Delivery in England: A National Observational Study

**DOI:** 10.64898/2026.12.07.26369861

**Authors:** Gabriele Kerr, Benedict WJ Hayhoe, Sara Sousi, Ana Luisa Neves

## Abstract

**Objectives:** To examine associations between area-level digital exclusion risk and virtual consultation activity and patient-reported experience in English general practice.

**Methods:** National observational study of 5,965 English general practices using 2025 primary care consultation data, the NHS Digital Exclusion Risk Atlas (DERA), and GP Patient Survey (GPPS) data. Mixed-effects models examined associations between practice-level DERA and practice-level outcomes. Outcomes were the percentage of synchronous appointments delivered virtually (telephone, video, or online); asynchronous online consultation rate; and GPPS-derived measures of digital service use and experience.

**Results:** In 2025, 33.6% of 327,654,266 synchronous appointments occurred virtually and there were 1,276 asynchronous online consultations per 1,000 patients. After including ICB-level random effects, there was no average association between DERA and either synchronous virtual appointment percentage (*P*=0.123) or asynchronous online consultation rates (*P*=0.529). Higher DERA was associated with lower patient-reported use of online GP services, reduced reported ease of contacting practices (via website, NHS app, or phone), and poorer reported overall experience of care, including lower likelihood of usually seeing or speaking to a preferred healthcare professional.

**Discussion:** Area-level digital exclusion risk was associated with lower patient-reported digital service utilisation and poorer care experience, but not consistently with virtual consultation activity. Virtual consultations and online primary care services represent distinct dimensions of digital primary care and should not be treated as interchangeable indicators of digital inclusion.

**Conclusions:** Digital exclusion measures such as DERA may help practices and commissioners tailor local service provision to population needs, supporting more equitable configurations of digital and non-digital access.

**Summary box:** What is already known on this topic

Digital primary care has expanded substantially in England, but multidimensional barriers to digital inclusion may contribute to inequalities in access to and experience of care.

The NHS Digital Exclusion Risk Atlas (DERA) identifies populations at increased risk of digital exclusion, but its relationship with digital primary care activity and patient experience has not been evaluated nationally.

**What this study adds:** Across 5,965 English general practices, after accounting for variation between Integrated Care Boards (ICBs), there was no average association between DERA and virtual consultation activity and there was local heterogeneity in the relationship between DERA and service activity.

Higher practice-level DERA was associated with lower patient-reported use of online GP services (e.g., online forms, prescriptions, or appointment booking) and less favourable patient-reported experiences of care.

**How this study might affect research, practice or policy:** Commissioners and researchers should evaluate digital inclusion using patient uptake and experience measures alongside consultation rates, accounting for local system context.

Digital transformation should preserve accessible non-digital routes to care to avoid exacerbating inequalities among populations at risk of digital exclusion.

## INTRODUCTION

Digital health technologies are increasingly embedded in NHS primary care in England, supported by wider policy ambitions for digitally enabled models of care.^1^ GP practices are required to offer online consultation systems and, from October 2025 must keep online consultation tools operational throughout core hours.^2,3^ The expansion of virtual synchronous consultations (i.e., telephone and video) and asynchronous online routes for requesting appointments and advice have created additional ways patients can contact their practice. These approaches may improve care access, convenience, and service efficiency, but may widen existing inequalities in access to primary care if patients cannot use digital services effectively, or if alternative routes to access become limited.^4–6^

Digital exclusion is an important determinant of healthcare access and experience.^5^ It is multidimensional, encompassing connectivity, affordability, skills, confidence, health-related limitations, and trust, and is unevenly distributed, intersecting with age, socioeconomic disadvantage, and disability.^7^ Digital service provision also varies across practices according to organisational capacity, policy, local care demand, and population needs, and practice and patient factors may interact to shape patterns of digital healthcare use.^8^ Practices serving populations of higher digital exclusion risk may offer fewer digital health services due to concerns about accessibility or feasibility. Alternatively, practices may expand digital health services to overcome barriers to conventional access, respond to demand, or increase service flexibility. The relationship between population-level digital exclusion risk and digital service provision is therefore unclear.

Understanding this relationship requires consideration of both digital health services provision and patients’ reported use and experience of them. Existing research often examines individual components of digital exclusion, limiting assessment of cumulative disadvantage.^9–11^ Composite area-level indices offer an alternative by combining multiple indicators to identify areas where populations may face greater barriers to digital participation and support population-level planning.^10^ The NHS England Digital Exclusion Risk Atlas (DERA) was developed to support health and care system planning.^12,13^ DERA combines indicators representing prerequisites for digital participation and population characteristics influencing digital engagement into a composite score available at Lower Layer Super Output Area (LSOA) level. DERA provides a framework for examining associations between area-level digital exclusion and primary care delivery and experience.

Previous research suggests that online consultation system use, practice characteristics, and patient-reported experience vary with implementation and the sociodemographic characteristics of the practice population.^11,14^ However, less is known about whether multidimensional, area-level digital exclusion risk is associated with the delivery of digital primary care services, patients’ reported use of these services, and their experiences of care. In particular, it is unknown whether practices serving populations at higher risk of digital exclusion deliver different proportions of synchronous virtual appointments or receive different volumes of patient-initiated online consultations, or whether these patterns correspond with patient-reported outcomes. Examining service delivery, patient-reported use, and care experience together can therefore help clarify how area-level digital exclusion risk relates to different dimensions of digital primary care.

This study investigated the relationship between practice-level DERA and digital primary care delivery and patient-reported experience in England. Specifically, this study examined associations between DERA and (1) the proportion of synchronous appointments delivered virtually; (2) rates of patient-initiated asynchronous online consultations; and (3) patient-reported use of digital primary care services and experiences of care. As a secondary objective, this study evaluated variation in frequency of synchronous virtual appointments and asynchronous online consultations by separate DERA domains.

## METHODS

### Study Design

Observational study of publicly available 2025 datasets of English GP practices, following STROBE guidelines.^15^

### DERA

DERA was commissioned by the NHS England Healthcare Inequalities Improvement Programme as an area-level measure of digital exclusion risk.^12,13^ The four constituent domains are:

1. Digital access and capability: fixed broadband inadequacy, mobile broadband coverage, digital skills and confidence proxy.
2. Affordability and economic pressures: communication affordability pressure, housing insecurity proxy, income deprivation.
3. Ability and skills: low educational attainment, English language support needs, disability and long-term illness.
4. Agency, motivation and trust: older age structure (i.e., residents aged ≥65 years per 1,000 residents), living alone in later life, trust and online safety concern proxy.

A higher DERA value indicates a higher risk of digital exclusion. Variable measures used to calculate DERA were based on data from 2025 or recent previous years.^12,13^

### Practice Characteristics

Practice characteristics were DERA score, list size, full-time-equivalent (FTE) GP staff count, and percentage of patients who were female, of a white ethnic background, or resident in urban LSOAs (**Table 1**). These factors were selected based on known correlates of digital healthcare uptake and primary care capacity or appointment activity.^16,17^ For each practice, patient list size and the total number of FTE GP staff were averaged across the year, while the appointment numbers were totalled.

**Table 1.** – Variable definitions and data sources.

| **Item** | **Definition** | **Source** |
|---|---|---|
| List size | Number of registered patients at a practice, here averaged across the 12 months of 2025. | NHS Digital ‘*Patients Registered at a GP Practice*’ monthly series for 2025.<sup>21</sup> |
| Female patient percentage | Percentage of registered patients at a practice with a sex of ‘female’. | NHS Digital ‘*Patients Registered at a GP Practice*’ monthly series for 2025.<sup>21</sup> |
| White patient percentage | Percentage of patients at a practice who described themselves as being of a White ethnicity in the GPPS survey. | NHS 2026 ‘*GP Patient Survey*’ publication (data collected in 2025).<sup>19</sup> |
| Urban patient percentage | Percentage of registered patients at a practice who were resident in an urban LSOA. | ONS ‘*Rural Urban Classification (2021) of LSOAs in EW’*<sup>18</sup> combined with LSOA-level list size data from NHS Digital ‘*Patients Registered at a GP Practice*’ monthly series for 2025.<sup>21</sup> |
| GP FTE | Count of full-time-equivalent general practitioners. | NHS Digital ‘*General Practice Workforce*’ data for 2025.<sup>22</sup> |
| Virtual consultation activity: Virtual synchronous consultation percentage | The percentage (0 to 100%) of synchronous attended appointments at a primary care practice which were recorded as having occurred via the telephone, video, or online means. | NHS Digital ‘*Appointments in General Practice*’ <sup>23</sup> monthly data for 2025. |
| Virtual consultation activity: Asynchronous online consultation rate | The count of asynchronous patient-initiated online consultations per 1,000 patients registered at a given practice. Practices with 12 months of data were included in analyses. | NHS Digital ‘*Submissions via Online Consultation Systems in General Practice*’ monthly series for 2025.<sup>24</sup> |
| Patient-reported service utilisation and experiences | Each measure is a weighted proportion from zero to one, with one representing that 100% of patients provided an affirmative response. These proportions were weighted to account for differences between the total registered patients at a practice and the patients who participated in the survey.<sup>19</sup> More information is given in Table 2 and Supplementary Table S1. | NHS 2026 ‘*GP Patient Survey*’ (data collected in 2025).<sup>19</sup> |

Asynchronous patient-initiated online consultation data includes data only from the practices and ten online consultation suppliers currently participating in the NHS Digital data collection.<sup>24</sup> Analyses of this outcome included only those 4,760 practices with 12 months of 2025 data.

The number of patients resident in each LSOA was divided by the total number of patients registered at the practice. Weighted practice-level DERA scores were then calculated by summing each LSOA’s DERA score multiplied by its weight. Similarly, LSOAs can be classified as rural or urban,^18^ coded as zero or one, respectively. Multiplying urban status by the LSOA weights and summing produced an urban ‘score’ approximating the proportion of registered patients resident in urban LSOAs.

Practices were excluded if they had zero recorded appointments or a list size of <100 patients (n = 59). This was to remove inactive practices and avoid the low precision of small practices. Practices were further excluded if they were “GP at Hand” surgeries (n = 38) as these practices are likely not representative in terms of wider virtual consultation or digital engagement patterns. Lastly, practices were excluded if they lacked ethnicity or GP workforce information (n = 189), giving a final sample of 5,965 practices (95.4% of 6,251).

### Variables

Three practice-level digital healthcare activity outcomes were examined: 1) the percentage of synchronous appointments which occurred virtually (telephone, video, or online); 2) the rate of patient-initiated asynchronous online consultations; and 3) patient-reported care experiences from the 2025 GP Patient Survey (GPPS) (**Table 1, Supplementary Table S1**).^19^ A total of 18 GPPS questions were selected based on relevance to digital or non-digital contact methods or service experience. The proportion of patients reporting they usually saw or spoke to their preferred healthcare professional captures a patient-reported component of relational continuity.^20^

Asynchronous patient-initiated online consultation data includes data only from the practices and ten online consultation suppliers currently participating in the NHS Digital data collection.^24^ Analyses of this outcome included only those 4,760 practices with 12 months of 2025 data.

### Statistical Analyses

The proportion of synchronous appointments which occurred virtually was modelled using a beta-binomial regression model, with total synchronous appointments as the denominator. Asynchronous online consultations were modelled using negative binomial regression, to account for overdispersion, with an offset for practice list size. For each GPPS item, a beta regression model was constructed, weighted by the number of survey responses. Regression models were adjusted for practice-level DERA score, urban score, female percentage, white percentage, and FTE GPs. The GPPS models were additionally adjusted for the practice synchronous virtual appointment percentage and log-transformed list size.

Sensitivity analyses redefined virtual synchronous appointments to include only video or online means, and examined DERA sub-domains. All models included an ICB random intercept to account for clustering. Random-intercept models were compared with random-slope models, in which the effect of DERA was allowed to vary by ICB, and the random-slope models showed superior AIC, BIC and log-likelihood (**Supplementary Table S2**) and were used as the final models. For the video/online outcome, the random slope variance was estimated at zero (singular fit with a non-positive-definite Hessian); the random-intercept model was therefore used.

Model coefficients and 95% confidence intervals (CI) were obtained from each model. For the purposes of interpretability, predicted values of the synchronous and asynchronous consultation outcomes by focal predictor values were calculated, holding other covariates at their means. Similarly, for each GPPS outcome, the average marginal effect on the outcome scale for a 10-unit increase in the focal predictor were obtained. Data preparation and analysis were conducted in R version 4.6.1,^25^ using the packages tidyverse 2.0.0, glmmTMB 1.1.14, and marginaleffects 0.32.0.^26–28^

## RESULTS

The 5,965 practices included had a mean (standard deviation, SD) DERA score of 30.8 (SD 5.9), ranging from 10.7 to 59.0. Across DERA domains one to four, the mean (SD) values were 29.1 (15.4), 30.6 (11.2), 32.8 (9.3), and 29.8 (9.7), respectively. In 2025, 33.6% of the 327,654,266 total synchronous appointments occurred virtually, and, per 1,000 patients, there were 5,294 total synchronous appointments, 1,276 asynchronous online consultations, and 1.2 FTE GPs. Distributions of DERA scores and consultation activity outcomes are shown in **Supplementary Figures S1** to **S4**.

A higher mean proportion of patients in the lowest DERA quartile were resident in urban areas (**Table 1**). Between the lowest and highest DERA score quartile, the total synchronous appointment rate increased on average from 4,762 to 5,868 per 1,000 patients, the mean asynchronous online consultation rate decreased from 1,286 to 972 per 1,000 patients, and the mean synchronous virtual appointment percentage decreased from 34.3% to 28.6%.

The mean number of GP practices per ICB was 142.0 (SD 83.8). Summaries of ICB characteristics can be found in **Supplementary Figures S5** to **S11**. Mean DERA score across ICBs ranged from 21.7 (SD 5.0) in South West London to 39.2 (SD 5.4) in Norfolk and Waveney.

### Practice DERA and synchronous virtual appointments

In a multivariable ICB random intercept model, a 10-unit increase in DERA score was associated with a 4.3% decrease in the odds of synchronous appointments being delivered virtually (95%CI: 0.0 to 8.1 %, *P*=0.036).

In the final model which allowed the DERA association to vary by ICB using a random slope, there was no evidence for an overall association between DERA and the proportion of synchronous appointments delivered virtually (*P*=0.123) (**Figure 1, Supplementary Table S3**). Baseline log-odds of a virtual appointment across ICBs (random intercept SD: 0.215; 95%CI: 0.168 to 0.274). The correlation between the random slope and random intercept was 0.164. The estimated ICB-specific odds ratios for a 10-unit increase in DERA ranged from 0.76 to 1.20.

**Figure 1.**
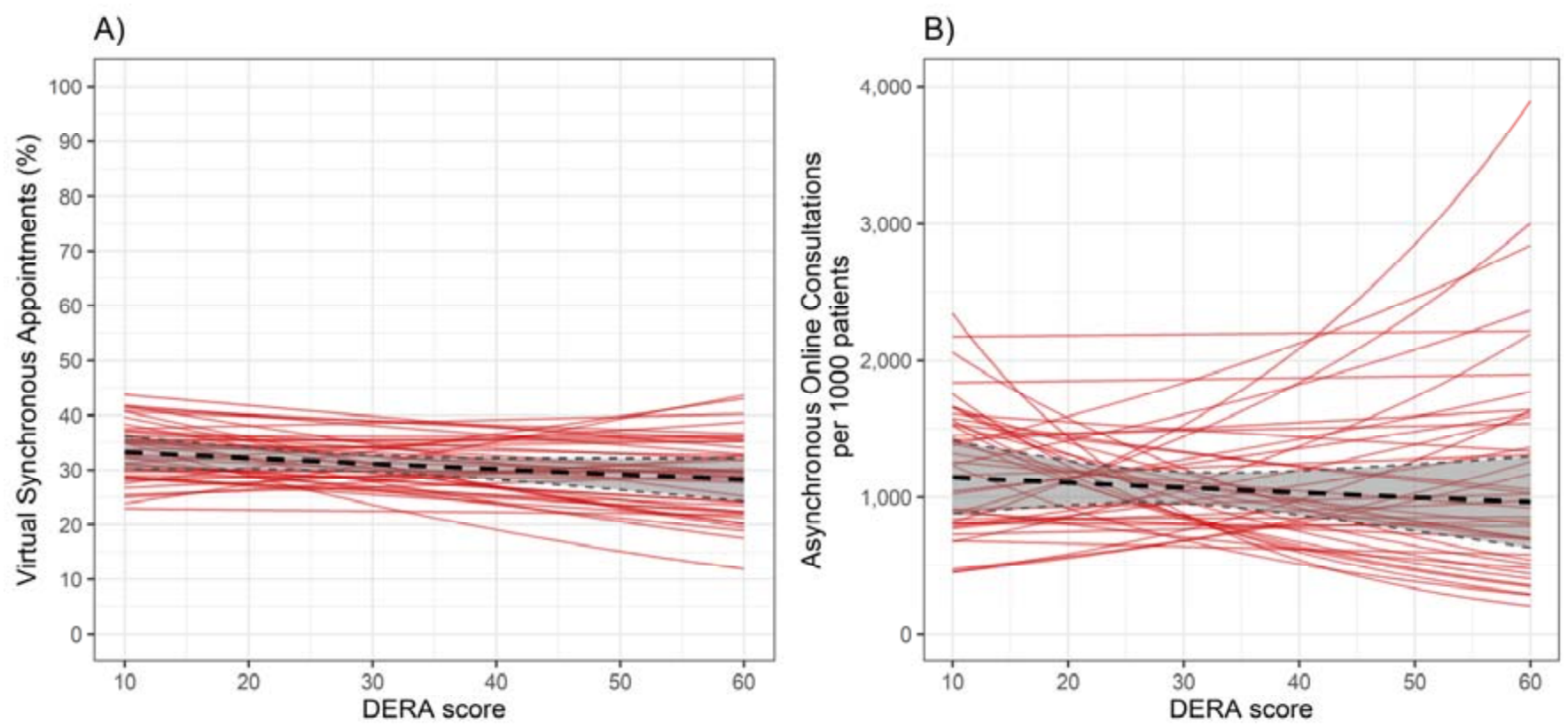
– Marginal predicted A) percentage of synchronous appointments which occurred virtually, and B) asynchronous online consultations rate, by practice DERA score. The average population level fixed effect of DERA score is shown as a black dashed line bounded by grey 95% confidence intervals. Red coloured solid lines indicate ICB-specific slopes. Estimates are derived from mixed-effects models adjusted for practice-level DERA score, female patient percentage, white patient percentage, urban score, and GP FTE. Models included an ICB random slope for the DERA effect. Predictions were generated holding covariates at their means; the number of patients was set at 1,000 for panel B.

As a sensitivity analysis restricted to video and online appointments, a 10-unit increase in DERA was associated with 10.2% lower odds of a video or online appointment in the random-intercept model (95% CI 4.2 to 15.7%, *P*=0.002) (**Supplementary Table S3**).

**Table 2.**
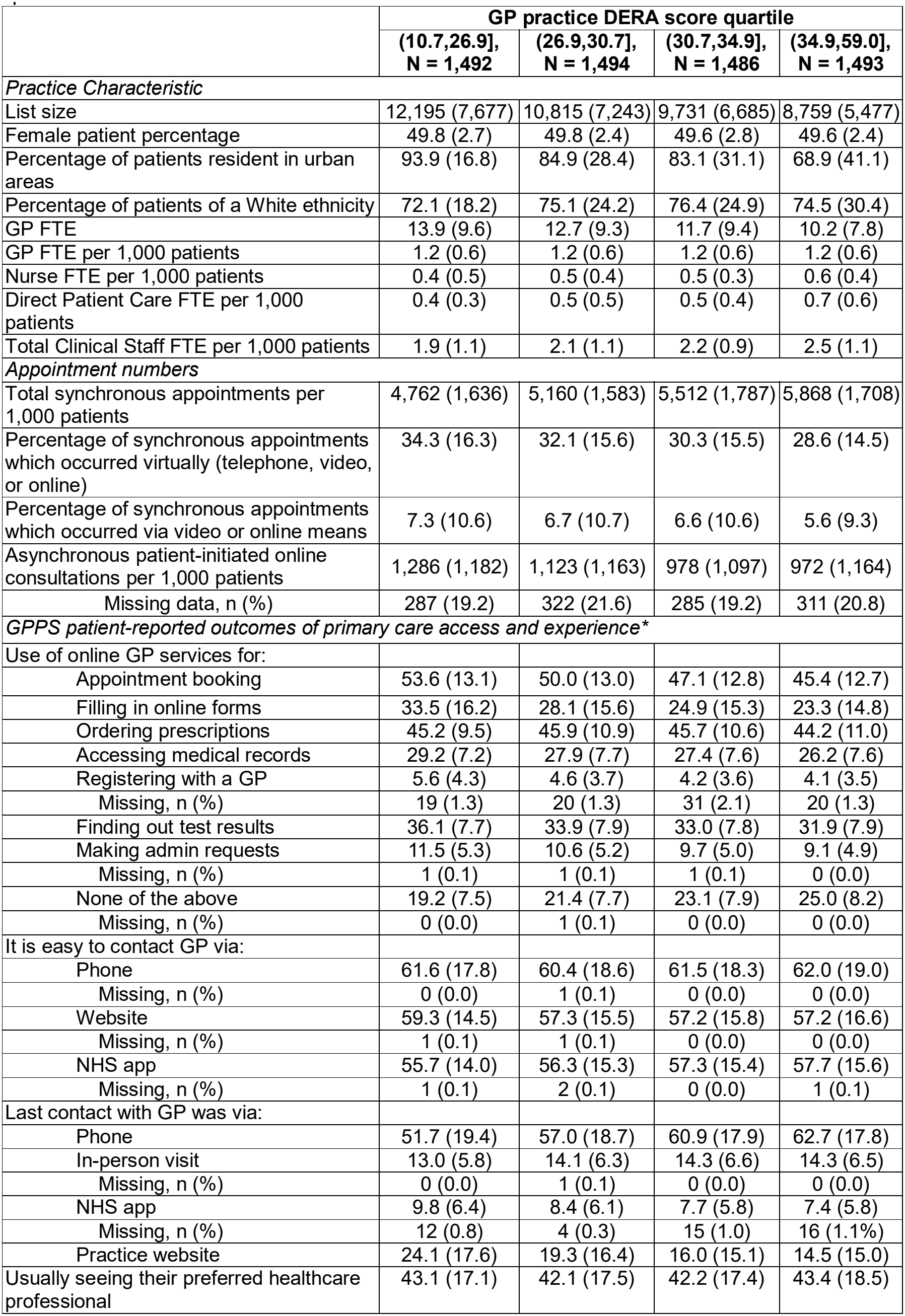
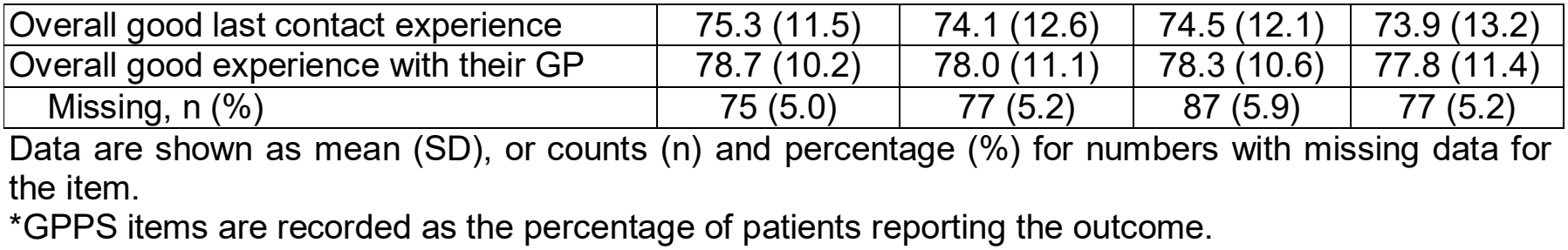
– Characteristics of 5,965 GP practices in England by practice-level DERA score quartile.

### Practice DERA and asynchronous online consultations

In a multivariable negative binomial model without random effects, a 10-unit increase in DERA score was associated with an 11.0% (95%CI: 6.3 to 15.5%, *P*<0.0001) decrease in patient-initiated asynchronous online consultation rates. This association was attenuated to the null upon inclusion of an ICB random intercept (*P*=0.287).

In the final model with a DERA by ICB random slope (**Supplementary Table S3**), there was no overall association between DERA score and asynchronous online consultation rates (*P*=0.529). Baseline online consultation rates varied across ICBs (random intercept SD: 0.330; 95%CI: 0.255 to 0.426) (**Figure 1**). The correlation between the ICB random intercepts and slopes was positive (0.208). The estimated ICB-specific rate ratios for a 10-point increase in DERA ranged from 0.61 to 1.37.

### DERA domain analyses

Only DERA domain four (agency, motivation and trust) showed a statistically significant association with the primary appointment activity outcomes (**Figure 2, Supplementary Table S3**). A 10-unit increase in DERA domain four was associated with a 6.7% (95%CI: 2.1 to 11.0%, *P*=0.004) decrease in the odds of a synchronous virtual appointment and a 9.0% (95%CI: 1.6 to 15.9%, *P*=0.018) lower rate of asynchronous online consultations. For video/online synchronous appointments, a 10-unit increase in DERA was association with a 9.0% (95%CI: 4.8 to 13.1%, *P*<0.0001) and a 7.8% (95%CI: 3.9 to 11.8%) decrease in odds for domains two and three, respectively, while there was no difference found for the other domains.

**Figure 2.**
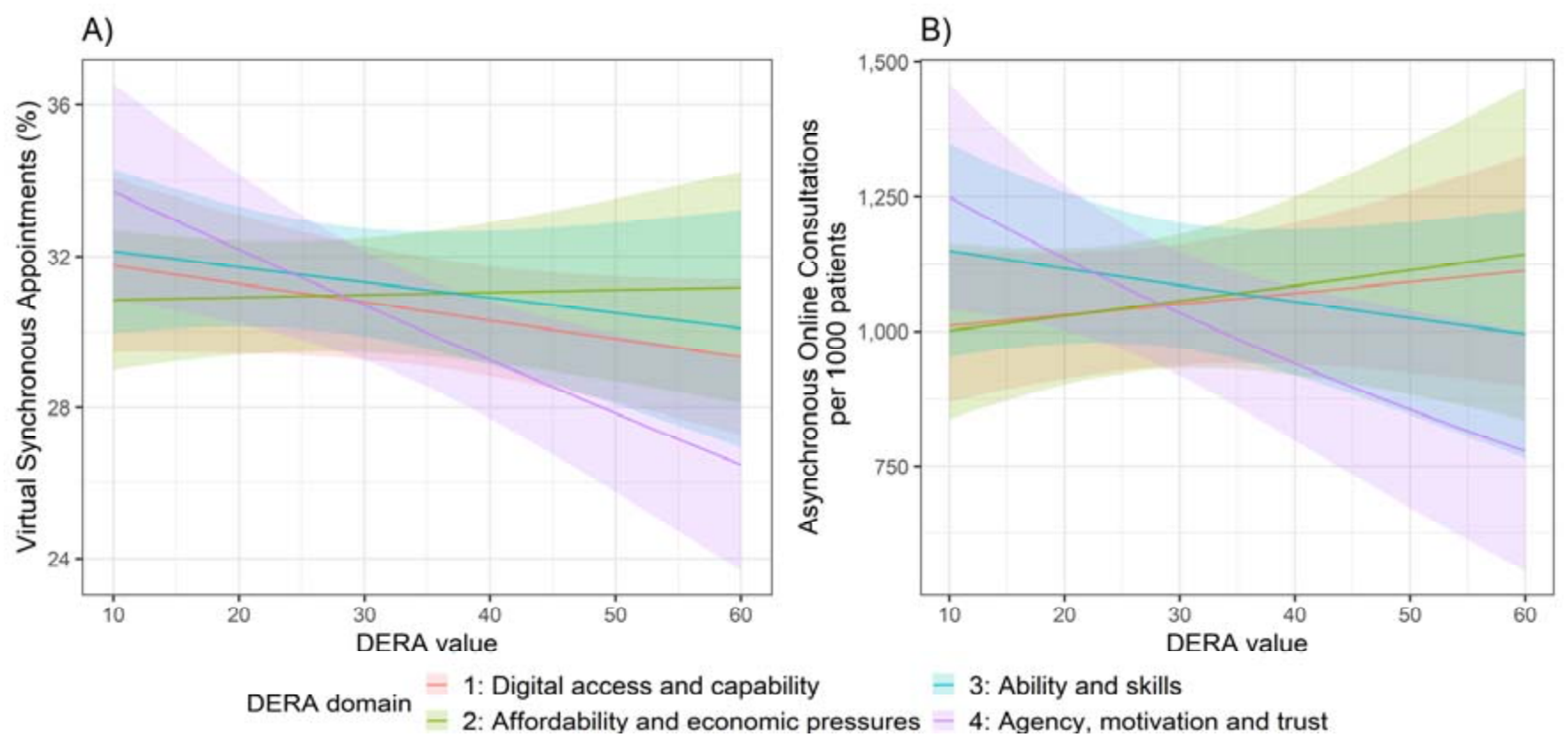
– Marginal predicted A) percentage of synchronous appointments which occurred virtually, and B) asynchronous online consultations rate, by DERA domain. Estimates are derived from mixed-effects models adjusted for practice-level DERA domain score, female patient percentage, white patient percentage, urban score, and FTE GPs, with a DERA domain score by ICB random slope. Predictions were generated holding covariates at their means; the number of patients was set at 1,000 for B).

### Patient-reported outcomes of primary care access and experience

Higher DERA scores were associated with lower proportions of patients reporting recent use of online GP services, digital contact routes (practice website or NHS app), or that contacting the practice digitally or by telephone was easy, and greater proportions reporting telephone or in-person last contacts (**Figure 3**, **Supplementary Table S4**). A 10-unit increase in DERA score was associated with 3.0 percentage-point (95%CI: 1.9 to 4.0, *P*<0.0001) and 4.0 percentage-point (95%CI: 2.8 to 5.3, *P*<0.001) decrease in proportions of patients reporting a good overall GP practice experience or last-contact experience, respectively. A 10-unit increase in practice DERA was also associated with 4.1 percentage-point (95%CI: 2.2 to 6.1, *P*<0.0001) lower proportion reporting usually seeing or speaking to a patient’s preferred healthcare professional.

**Figure 3.**
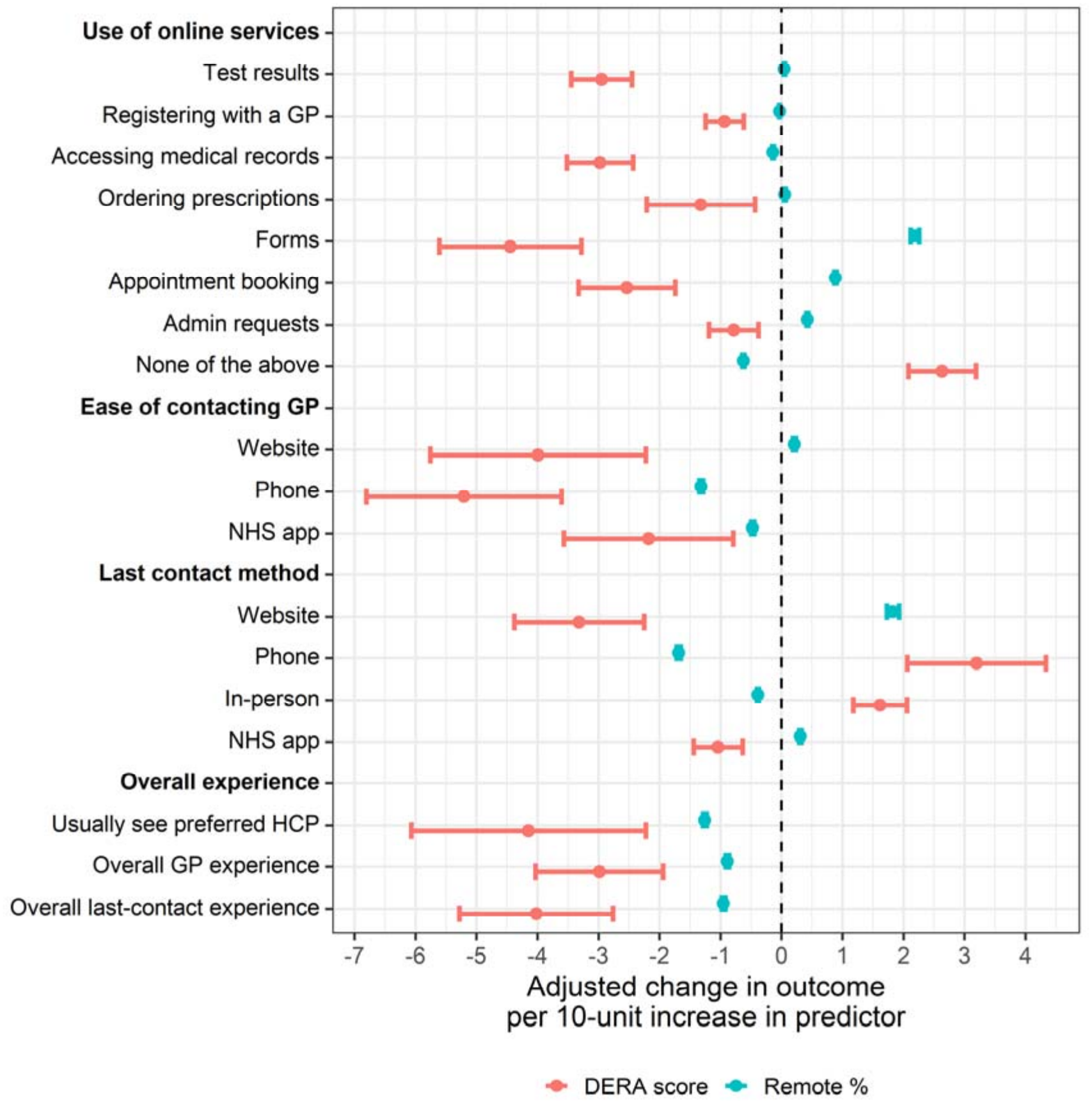
– Absolute percentage-point change in each GPPS item, and 95% CI, associated with a 10-unit increase in practice DERA score or percentage of synchronous virtual appointments. Estimates were derived from mixed-effects models adjusted for practice-level DERA score, percentage of synchronous appointments occurring virtually, female patient percentage, White patient percentage, urban score, and FTE GPs, with a DERA-by-ICB random slope. The vertical dashed line indicates a null effect of 0 change in the outcome. HCP = healthcare professional.

Practices with higher synchronous virtual appointment percentages had higher adjusted proportions of patients reporting recent use of certain online GP services and digital last contacts (**Figure 3**, **Supplementary Table S4**). Higher synchronous virtual appointment percentages were associated with poorer reported experience outcomes and percentages reporting usually seeing or speaking to their preferred healthcare professional, but effect sizes were small (**Figure 3**).

Each additional 1 FTE GP was associated with 2-3 percentage-point higher proportions reporting that it was easy to contact the practice, a good last contact or overall GP experience, or usually seeing a preferred healthcare professional (**Supplementary Figure S13**, **Supplementary Table S4**).

## DISCUSSION

This study examined the relationship between practice-level digital exclusion risk, as measured by DERA, and digital primary care delivery and experience. In final models allowing associations to vary across ICBs, DERA was not associated with a consistent national pattern of virtual appointment delivery, and associations with synchronous virtual appointments and asynchronous online consultations differed across ICBs. However, higher DERA was associated with lower patient-reported use of online GP services, reduced ease of contacting practices through digital methods, and poorer patient experience. Together, these findings indicate that virtual consultation activity, digital engagement, and patient experience represent related but distinct dimensions of digital primary care.

Virtual consultation activity and use of online primary care services represent distinct dimensions of digital engagement. Consultation activity is largely shaped by clinical, organisational, and system-level factors. In practices operating online-first or total triage systems, patients may be required to submit an online request as their initial point of contact,^2^ while consultation modality may be determined according to appointment availability or organisational constraints. In contrast, although also influenced by practice-level arrangements and service availability, use of online primary care services such as the practice website or NHS app may depend more directly on patients’ digital access, capabilities, confidence, and motivation to use these services. Use of digital services and virtual consultations should therefore not be interpreted as direct indicators of patient preference or digital capability.^4–6,9^

Higher practice-level digital exclusion risk was associated with lower proportions of patients reporting use of online GP services across several functions. This may reflect differences in patients’ ability, confidence, and opportunities to engage with digital services.^5^ Higher DERA was also associated with less favourable relational continuity and overall patient care experience. Practices with higher DERA tended to be more rural, had smaller list sizes, and recorded higher appointment rates, potentially reflecting differences in population healthcare needs and service delivery contexts. Although overall clinical workforce provision was higher in practices with greater digital exclusion risk, GP FTE per patient was relatively constant across DERA quartiles. These contextual differences may contribute to variation in patient experiences of access and continuity. However, these associations should not be attributed solely to digital exclusion. DERA incorporates sociodemographic and health-related characteristics that may independently influence access, experience, and continuity. Associations may therefore reflect overlapping forms of disadvantage.

The estimated association between DERA and virtual consultation activity varied across ICBs, suggesting that virtual consultations are context-dependent, rather than primarily determined by population-level digital exclusion. Virtual consultations reflect patient behaviour within an organisational and clinical context.^8^ These findings align with wider evidence that effects of online and virtual care depend on how digital systems are implemented and incorporated into service delivery.^11,29^

Only DERA domain four was associated with synchronous virtual appointments and asynchronous online consultations. This domain includes indicators of older population structure, living alone in later life, and trust and online safety proxies, suggesting that social and behavioural factors may influence digital health service use.^12^

### Strengths and limitations

This study used data from 5,965 practices and over 327 million synchronous appointments to provide a large-scale assessment of how digital exclusion risk relates to multiple dimensions of primary care activity.

Several limitations should be considered. First, this was a cross-sectional ecological analysis of aggregated English GP practice data using a population-level risk index that relies partly on proxy indicators.^12^ Consequently, individual-level digital capability, preferences, and experiences cannot be inferred, causal relationships cannot be established, and findings may not generalise outside of this context. Second, GPPS responses may remain vulnerable to non-response bias despite survey weighting. Third, other potentially relevant determinants of access and experience were not available. Factors such as patient complexity or practice access models may partly explain associations between consultation modality, digital service uptake, and patient experience. Residual confounding is therefore likely.

### Implications for policy, practice, and research

The NHS Long Term Plan and subsequent digital transformation initiatives have promoted digitally enabled primary care towards improving accessibility, while digital exclusion has been identified as an important contributor to healthcare inequalities.^1,12^ The present findings suggest that digital exclusion measures such as DERA may be most valuable for identifying population need and targeting support, rather than predicting virtual consultation activity. In particular, DERA could help practices and ICBs to identify population-level needs and tailor digital and non-digital access routes to local needs.

This is particularly important given that availability of alternative access routes and degree of patient choice of their preferred consultation modality, may vary between practices. Evidence from the British Medical Association illustrates how digital access requirements may influence the availability of alternative consultation routes: following the introduction of contractual requirements for online consultation tools in October 2025, 42% of the 1,341 English practices surveyed reported reducing face-to-face appointment availability.^30^ Digital transformation should therefore support locally responsive access models, rather than assume that increasing that increased digital provision improves accessibility for all populations.

Virtual consultation activity should not be evaluated in isolation as an indicator of successful or equitable digital transformation. A high proportion of virtual consultations does not necessarily indicate that a population is well served by digital primary care, nor does a lower proportion necessarily indicate poor digital access. Evaluation should instead incorporate measures of service availability, accessibility, engagement, and experience.

## Conclusions

Higher practice-level digital exclusion was associated with lower patient use of digital primary care services and poorer patient-reported experience, but not with a consistent national pattern of virtual consultation delivery. Virtual consultation activity and use of online primary care services capture distinct dimensions of digital primary care and should not be treated as interchangeable indicators of digital inclusion. Evaluations of digital transformation should consider service use, access, and patient experience together.

## Contributor Statement

GK conceptualised the study, developed the methodology, undertook data curation, formal analysis, and visualisation, and wrote the original draft of the manuscript. ALN, BH, and SS critically reviewed the manuscript. All authors read and approved the final manuscript.

## Data Availability Statement

Data and code used in this study is available at: https://github.com/kerrg916/DERA_primary_care, or are otherwise publicly available.

## Data Availability

https://gp-patient.co.uk/

## Acknowledgements

GK, ALN, and SS are supported by the National Institute of Health and Care Research (NIHR) Patient Safety Research Collaboration (PSRC) of Northwest London; ALN and BH are supported by the NIHR Applied Research Collaboration (ARC) London. The views expressed in this article are those of the authors and do not necessarily reflect the views of the NIHR or Department of Health and Social Care.

## References

(1) NHS England. The NHS Long Term Plan. NHS England. 2019.

(2) NHS England. *Online consultations – frequently asked questions and support resources.* 2025. https://www.england.nhs.uk/long-read/online-consultations-frequently-asked-questions/.

(3) NHS England. *Digital requirements guidance.* https://www.england.nhs.uk/gp/investment/gp-contract/digital-requirements-guidance/.

(4) van Deursen AJ, van Dijk JA. The first-level digital divide shifts from inequalities in physical access to inequalities in material access. New Media & Society. 2019; 21 (2): 354–375. 10.1177/1461444818797082.

(5) van Kessel R, Wong BLH, Clemens T, Brand H. Digital health literacy as a super determinant of health: More than simply the sum of its parts. Internet interventions : the application of information technology in mental and behavioural health. 2022; 27 100500. 10.1016/j.invent.2022.100500.

(6) Wang S, Killedar A, Von Huben A, Norris S, Wilson A. Evaluation of health equity frameworks in telehealth and digital health: a systematic review and narrative synthesis. Frontiers in public health. 2026; 13 1690117. 10.3389/fpubh.2025.1690117.

(7) Wilson S, Tolley C, McArdle R, Slight R, Slight S. Who is most at risk of digital exclusion within healthcare? The International journal of pharmacy practice. 2024; 32 (Supplement_1): i3–i4. 10.1093/ijpp/riae013.004.

(8) Greenhalgh T, Wherton J, Papoutsi C, Lynch J, Hughes G, A’Court C, et al. Beyond adoption : a new framework for theorizing and evaluating nonadoption, abandonment, and challenges to the scale-up, spread, and sustainability of health and care technologies. Journal of Medical Internet Research. 2017; 19 (11): 10.2196/jmir.8775.

(9) Xue Z, Zhou N, Wu Y, Qi H. Digital exclusion in healthcare services: a scoping review. International journal for equity in health. 2026; 25 (1): 37. 10.1186/s12939-025-02755-1.

(10) Mee P, Gussy M, Huntley P, Kenny A, Jarratt T, Kenward N, et al. Digital exclusion as a barrier to accessing healthcare: a summary composite indicator and online tool to explore and quantify local differences in levels of exclusion. Universal access in the information society. 2025; 24 (2): 1425–1437. 10.1007/s10209-024-01148-5.

(11) Ge X, Chappell P, Ledger J, Bakhai M, Clarke GM. The Use of Online Consultation Systems and Patient Experience of Primary Care: Cross-Sectional Analysis Using the General Practice Patient Survey. Journal of medical Internet research. 2024; 26 (12): e51272. 10.2196/51272.

(12) SCW Geospatial Services. *National Digital Exclusion Risk Atlas (DERA) Methodology.* https://storymaps.arcgis.com/stories/ff4fc05dd53f4d5db0bde0cf10bdecc6 [Accessed Jun 7, 2026].

(13) NHS England. *The Digital Exclusion Risk Atlas (DERA).* https://www.england.nhs.uk/about/equality/equality-hub/national-healthcare-inequalities-improvement-programme/the-digital-exclusion-risk-atlas/ [Accessed June 6, 2026].

(14) Burch P, McManus E, Lau Y, Walter A, Whittaker W. Exploring the relationship between provision of online consultations in general practice and patient experience: an observational study in England. British journal of general practice. 2026; 76 (suppl 1): bjgp26X745137. 10.3399/bjgp26X745137.

(15) von Elm E, Altman D, Egger M, Pocock S, Gotzsche P, Vandenbroucke J. The Strengthening the Reporting of Observational Studies in Epidemiology (STROBE) Statement: guidelines for reporting observational studies. https://www.goodreports.org/.

(16) Parisi R, Lau Y, Bower P, Checkland K, Rubery J, Sutton M, et al. Predictors and population health outcomes of persistent high GP turnover in English general practices: a retrospective observational study. BMJ quality & safety. 2023; 32 (7): 394–403. 10.1136/bmjqs-2022-015353.

(17) Goldberg N, Herrmann C, Di Gion P, Hautsch V, Hefter K, Langebartels G, et al. Sociodemographic and Socioeconomic Determinants for the Usage of Digital Patient Portals in Hospitals: Systematic Review and Meta-Analysis on the Digital Divide. Journal of medical Internet research. 2025; 27 (S 01): e68091. 10.2196/68091.

18. (18) ONS Geography. Rural Urban Classification (2021) of LSOAs in EW. https://geoportal.statistics.gov.uk/datasets/9dbf7613cbb147b8bb8627ddb3568cff_0/explore [Accessed 01/07/2026].

(19) NHS. *GP Patient Survey.* https://gp-patient.co.uk/ [Accessed Jul 13, 2026].

(20) Tammes P, Morris RW, Murphy M, Salisbury C. Is continuity of primary care declining in England? Practice- level longitudinal study from 2012 to 2017. *British Journal of General Practice.* 2021; 71 (707): e432–e440. 10.3399/BJGP.2020.0935.

(21) NHS Digital. *Patients Registered at a GP Practice.* https://digital.nhs.uk/data-and-information/publications/statistical/patients-registered-at-a-gp-practice [Accessed Jul 6, 2026].

(22) NHS Digital. *General Practice Workforce.* https://digital.nhs.uk/data-and-information/publications/statistical/general-and-personal-medical-services [Accessed Jul 13, 2026].

(23) NHS Digital. *Appointments in General Practice.* https://digital.nhs.uk/data-and-information/publications/statistical/appointments-in-general-practice [Accessed Jul 6, 2026].

(24) NHS Digital. *Submissions via Online Consultation Systems in General Practice.* https://digital.nhs.uk/data-and-information/publications/statistical/submissions-via-online-consultation-systems-in-general-practice [Accessed Feb 2, 2026].

(25) R Core Team. R: A Language and Environment for Statistical Computing. Vienna, Austria: R Foundation for Statistical Computing. 2026.

(26) Arel-Bundock V, Greifer N, Heiss A. How to Interpret Statistical Models Using marginaleffects for R and Python. Journal of statistical software. 2024; 111 (9): 1–32. 10.18637/jss.v111.i09.

(27) Brooks M. E., Kristensen K, Benthem, Koen, J., van Magnusson A, Berg C.W., Nielsen A, et al. glmmTMB Balances Speed and Flexibility Among Packages for Zero-inflated Generalized Linear Mixed Modeling. The R journal. 2017; 9 (2): 378–400. 10.32614/RJ-2017-066.

(28) Wickham H &, Averick M &, Bryan J &, Chang W &, McGowan LD &, François R &, et al. Welcome to the tidyverse. Journal of Open Source Software. 2019; 4 (43): 1686. 10.21105/joss.01686.

(29) Campbell K, Greenfield G, Li E, O’Brien N, Hayhoe B, Beaney T, et al. The Impact of Virtual Consultations on the Quality of Primary Care: Systematic Review. Journal of Medical Internet Research. 2023; 25 (2): e48920. 10.2196/48920.

(30) British Medical Association. *Online consultation tools – managing patient care safely in compliance with practice contracts.* https://www.bma.org.uk/advice-and-support/gp-practices/safe-working-and-managing-workload/online-consultation-tools-managing-patient-care-safely-in-compliance-with-practice-contracts [Accessed 03/11/2026].

