## Supplementary Appendix for "Evaluating the Relationship Between Area-Level Digital Exclusion Risk and Digital Primary Care Delivery in England: A National Observational Study"

### Contents



- Tables ... 3
  - Table S1: Survey questions for the 2026 GPPS outcome items used in analyses. ... 3
  - Table S2: Summary measures and Likelihood ratio test results comparing random intercept only to random slope models for each consultation frequency outcome and DERA predictor. ... 4
  - Table S3: Effect estimates and 95% Confidence Intervals (CI) from multivariable models of three appointment outcomes. ... 5
  - Table S4: Effect estimates and 95% Confidence Intervals (CI) from multivariable beta regression models of GPPS item outcomes. ... 7
- Figures ... 11
  - Figure S1: Histogram of practice-level DERA scores. ... 11
  - Figure S2: Histogram of practice-level DERA scores for each of the four DERA sub-domains. ... 12
  - Figure S3: Histogram of the percentage of synchronous attended appointments which occurred virtually (i.e., via telephone, video, or online means). ... 13
  - Figure S4: Histogram of the number of asynchronous patient-initiated online consultations per 1000 registered patients. ... 14
  - Figure S5: Boxplots of overall DERA scores across practices in each Integrated Care Board in England ... 15
  - Figure S6: Boxplots of DERA domain 1 scores across practices in each Integrated Care Board in England. ... 15
  - Figure S7: Boxplots of DERA domain 2 scores across practices in each Integrated Care Board in England. ... 16
  - Figure S8: Boxplots of DERA domain 3 scores across practices in each Integrated Care Board in England. ... 16
  - Figure S9: Boxplots of DERA domain 4 scores across practices in each Integrated Care Board in England. ... 17
  - Figure S10: Boxplots of the percentage of synchronous appointments which occurred virtually across practices in each Integrated Care Board in England ... 17
  - Figure S11: Boxplots of asynchronous online consultation rates across practices in each Integrated Care Board in England. ... 18
  - Figure S12: Absolute change in GPPS item, and 95% CI, associated with an increase in practice female percentage, white percentage, urban score, and GP FTE number. ... 19

### Tables

**Table S1: Survey questions for the 2026 GPPS outcome items used in analyses.**

Data were collected in 2025 and published in 2026.

| Question Number | Response option text | Display name |
| --- | --- | --- |
| 5 | Use of online GP services in the last 12 months - Filling in an online form to give information about a health issue % | Use online services for: forms |
| 5 | Use of online GP services in the last 12 months - Booking appointments % | Use online services for: appointment booking |
| 5 | Use of online GP services in the last 12 months – ordering repeat prescriptions % | Use online services for: ordering prescriptions |
| 5 | Use of online GP services in the last 12 months – accessing medical records % | Use online services for: accessing medical records |
| 5 | Use of online GP services in the last 12 months - Registering with a practice % | Use online services for: registering with a GP |
| 5 | Use of online GP services in the last 12 months – finding out test results % | Use online services for: test results |
| 5 | Use of online GP services in the last 12 months – making administrative request % | Use online services for: admin requests |
| 5 | Use of online GP services in the last 12 months - None of these % | Use online services for: none of the above |
| 2 | Ease of contacting GP practice using their website - % Summary result - Easy | Easy to contact GP via: website |
| 1 | Ease of contacting GP practice on the phone - % Summary result - Easy | Easy to contact GP via: phone |
| 3 | Ease of contacting GP practice using the NHS app - % Summary result - Easy | Easy to contact GP via: NHS app |
| 10 | How last tried to contact GP practice - Online, using the practice website % | Last contact: website |
| 10 | How last tried to contact GP practice - I phoned the practice % | Last contact: phone |
| 10 | How last tried to contact GP practice - I visited in person % | Last contact: in-person |
| 10 | How last tried to contact GP practice - Online, using the NHS App % | Last contact: NHS app |
| 16 | Overall experience when last contacted GP practice - % Summary result - Good | Overall good last contact experience |
| 32 | Overall experience of GP practice - % Summary result - Good | Overall good experience with GP |
| 7 | Frequency of seeing or speaking to preferred healthcare professional - % Summary result - Always or almost always, a lot of the time | Usually see a preferred HCP |

**Table S2: Summary measures and Likelihood ratio test results comparing random intercept only to random slope models for each consultation frequency outcome and DERA predictor.**

| DERA predictor | Model | AIC | BIC | Log Likelihood | deviance | $X^2$ | Degrees of freedom | *P* value |
|---|---|---|---|---|---|---|---|---|
| *Virtual synchronous appointment %* | | | | | | | | |
| Overall DERA score | RI | 121843.4 | 121897.0 | -60913.7 | 121827.4 | NA | NA | |
| Overall DERA score | RS | 121825.9 | 121892.9 | -60903.0 | 121805.9 | 21.5 | 2 | <0.0001 |
| Domain 1 | RI | 121843.4 | 121897.0 | -60913.7 | 121827.4 | NA | NA | |
| Domain 1 | RS | 121828.1 | 121895.1 | -60904.1 | 121808.1 | 19.3 | 2 | <0.0001 |
| Domain 2 | RI | 121847.4 | 121900.9 | -60915.7 | 121831.4 | NA | NA | |
| Domain 2 | RS | 121826.7 | 121893.6 | -60903.3 | 121806.7 | 24.7 | 2 | <0.0001 |
| Domain 3 | RI | 121845.2 | 121898.8 | -60914.6 | 121829.2 | NA | NA | |
| Domain 3 | RS | 121809.8 | 121876.8 | -60894.9 | 121789.8 | 39.4 | 2 | <0.0001 |
| Domain 4 | RI | 121833.4 | 121886.9 | -60908.7 | 121817.4 | NA | NA | |
| Domain 4 | RS | 121809.2 | 121876.2 | -60894.6 | 121789.2 | 28.1 | 2 | <0.0001 |
| *Online consultation rate* | | | | | | | | |
| Overall DERA score | RI | 95,849.3 | 95,901.0 | -47,916.6 | 95,833.3 | | | |
| Overall DERA score | RS | 95,829.1 | 95,893.7 | -47,904.5 | 95,809.1 | 24.2 | 2 | <0.0001 |
| Domain 1 | RI | 95,849.7 | 95,901.4 | -47,916.8 | 95,833.7 | | | |
| Domain 1 | RS | 95,846.5 | 95,911.1 | -47,913.2 | 95,826.5 | 7.2 | 2 | 0.028 |
| Domain 2 | RI | 95,849.6 | 95,901.4 | -47,916.8 | 95,833.6 | | | |
| Domain 2 | RS | 95,809.5 | 95,874.1 | -47,894.7 | 95,789.5 | 44.2 | 2 | <0.0001 |
| Domain 3 | RI | 95,846.8 | 95,898.5 | -47,915.4 | 95,830.8 | | | |
| Domain 3 | RS | 95,830.2 | 95,894.9 | -47,905.1 | 95,810.2 | 20.5 | 2 | <0.0001 |
| Domain 4 | RI | 95,841.6 | 95,893.3 | -47,912.8 | 95,825.6 | | | |
| Domain 4 | RS | 95,823.2 | 95,887.9 | -47,901.6 | 95,803.2 | 22.3 | 2 | <0.0001 |

**Table S3: Effect estimates and 95% Confidence Intervals (CI) from multivariable models of three appointment outcomes.**
All model predictors were centred. Models were run separately for the overall DERA score and for each DERA domain.

| Term | Virtual synchronous appointment percentage | | | Virtual synchronous appointment percentage (video/online appointments only) | | | Rate of asynchronous online consultations | | |
| --- | --- | --- | --- | --- | --- | --- | --- | --- | --- |
| | **Odds Ratio** | **95% CI** | ***P* value** | **Odds Ratio** | **95% CI** | ***P* value** | **Incident Rate Ratio** | **95% CI** | ***P* value** |
| *Model: overall DERA score* | | | | | | | | | |
| Digital exclusion score | 1.00 | 0.99 to 1.00 | 0.123 | 0.99 | 0.98 to 1.00 | 0.002 | 1.00 | 0.99 to 1.01 | 0.529 |
| Urban patient % | 1.04 | 1.02 to 1.07 | 0.001 | 1.04 | 1.00 to 1.08 | 0.078 | 1.07 | 1.03 to 1.11 | <0.0001 |
| Female patient % | 1.00 | 0.98 to 1.02 | 0.934 | 1.03 | 0.99 to 1.08 | 0.125 | 1.17 | 1.13 to 1.21 | <0.0001 |
| White patient % | 0.95 | 0.93 to 0.98 | 0.002 | 1.08 | 1.02 to 1.14 | 0.004 | 0.95 | 0.91 to 1.00 | 0.056 |
| GP FTE count | 1.09 | 1.07 to 1.12 | <0.0001 | 1.13 | 1.09 to 1.17 | <0.0001 | 1.30 | 1.26 to 1.35 | <0.0001 |
| *Model: DERA domain 1* | | | | | | | | | |
| Digital exclusion score | 1.00 | 0.99 to 1.00 | 0.143 | 1.00 | 1.00 to 1.00 | 0.839 | 1.00 | 1.00 to 1.01 | 0.445 |
| Urban patient % | 1.04 | 1.01 to 1.06 | 0.004 | 1.06 | 1.01 to 1.10 | 0.011 | 1.08 | 1.04 to 1.13 | <0.0001 |
| Female patient % | 1.00 | 0.98 to 1.02 | 0.925 | 1.03 | 0.99 to 1.07 | 0.146 | 1.17 | 1.13 to 1.21 | <0.0001 |
| White patient % | 0.97 | 0.94 to 1.00 | 0.059 | 1.10 | 1.04 to 1.15 | 0.001 | 0.97 | 0.92 to 1.02 | 0.235 |
| GP FTE count | 1.10 | 1.08 to 1.12 | <0.0001 | 1.14 | 1.1 to 1.17 | <0.0001 | 1.31 | 1.26 to 1.35 | <0.0001 |
| *Model: DERA domain 2* | | | | | | | | | |
| Digital exclusion score | 1.00 | 1.00 to 1.00 | 0.861 | 0.99 | 0.99 to 1.00 | <0.0001 | 1.00 | 1.00 to 1.01 | 0.468 |
| Urban patient % | 1.05 | 1.03 to 1.07 | <0.0001 | 1.03 | 0.99 to 1.07 | 0.152 | 1.08 | 1.04 to 1.12 | <0.0001 |
| Female patient % | 1.00 | 0.98 to 1.02 | 0.987 | 1.03 | 0.99 to 1.07 | 0.200 | 1.17 | 1.13 to 1.21 | <0.0001 |
| White patient % | 0.96 | 0.93 to 1.00 | 0.033 | 1.02 | 0.95 to 1.08 | 0.626 | 0.99 | 0.93 to 1.05 | 0.691 |
| GP FTE count | 1.10 | 1.08 to 1.12 | <0.0001 | 1.13 | 1.09 to 1.16 | <0.0001 | 1.31 | 1.26 to 1.35 | <0.0001 |
| *Model: DERA domain 3* | | | | | | | | | |
| Digital exclusion score | 1.00 | 0.99 to 1.00 | 0.368 | 0.99 | 0.99 to 1.00 | <0.0001 | 1.00 | 0.99 to 1.00 | 0.402 |
| Urban patient % | 1.05 | 1.03 to 1.07 | <0.0001 | 1.07 | 1.03 to 1.11 | 0.001 | 1.08 | 1.04 to 1.12 | <0.0001 |
| Female patient % | 1.00 | 0.98 to 1.02 | 0.996 | 1.03 | 0.99 to 1.07 | 0.160 | 1.17 | 1.13 to 1.21 | <0.0001 |
| White patient % | 0.95 | 0.92 to 0.98 | 0.002 | 1.07 | 1.01 to 1.12 | 0.018 | 0.95 | 0.90 to 1.00 | 0.064 |
| GP FTE count | 1.09 | 1.07 to 1.12 | <0.0001 | 1.13 | 1.09 to 1.17 | <0.0001 | 1.30 | 1.26 to 1.35 | <0.0001 |

| **Term** | **Virtual synchronous appointment percentage** | | | **Virtual synchronous appointment percentage (video/online appointments only)** | | | **Rate of asynchronous online consultations** | | |
| --- | --- | --- | --- | --- | --- | --- | --- | --- | --- |
| | **Odds Ratio** | **95% CI** | ***P* value** | **Odds Ratio** | **95% CI** | ***P* value** | **Incident Rate Ratio** | **95% CI** | ***P* value** |
| *Model: DERA domain 4* | | | | | | | | | |
| Digital exclusion score | 0.99 | 0.99 to 1.00 | 0.004 | 1.00 | 1.00 to 1.01 | 0.222 | 0.99 | 0.98 to 1.00 | 0.018 |
| Urban patient % | 1.04 | 1.02 to 1.07 | <0.0001 | 1.06 | 1.02 to 1.10 | 0.003 | 1.06 | 1.02 to 1.10 | 0.002 |
| Female patient % | 1.00 | 0.98 to 1.03 | 0.742 | 1.03 | 0.99 to 1.07 | 0.203 | 1.18 | 1.14 to 1.22 | <0.0001 |
| White patient % | 1.00 | 0.96 to 1.04 | 0.993 | 1.08 | 1.01 to 1.14 | 0.014 | 1.04 | 0.98 to 1.10 | 0.234 |
| GP FTE count | 1.10 | 1.08 to 1.12 | <0.0001 | 1.14 | 1.10 to 1.17 | <0.0001 | 1.30 | 1.26 to 1.35 | <0.0001 |

**Table S4: Effect estimates and 95% Confidence Intervals (CI) from multivariable beta regression models of GPPS item outcomes.**

All model predictors (except the list size offset) were centred.

| Predictor | Odds Ratio | | | Change in y for a 10-unit increase in x | |
| --- | --- | --- | --- | --- | --- |
| | **β** | **95% CI** | ***P* value** | **Estimate** | **95% CI** |
| *Ease of contacting the GP via the phone* | | | | | |
| Virtual synchronous appointment % | 0.56 | 0.55 to 0.56 | <0.0001 | -1.32 | -1.35 to -1.29 |
| DERA score | 0.98 | 0.97 to 0.99 | <0.0001 | -0.05 | -6.81 to -3.61 |
| Urban patient % | 0.85 | 0.85 to 0.85 | <0.0001 | -0.36 | -0.37 to -0.36 |
| Female patient % | 1.00 | 1.00 to 1.00 | 0.056 | -0.01 | -0.01 to 0.00 |
| White patient % | 1.06 | 1.05 to 1.06 | <0.0001 | 0.12 | 0.11 to 0.13 |
| GP FTE | 1.14 | 1.14 to 1.15 | <0.0001 | 2.99 | 2.92 to 3.06 |
| log(list size) | 0.44 | 0.43 to 0.44 | <0.0001 | | |
| *Ease of contacting the GP via the website* | | | | | |
| Virtual synchronous appointment % | 1.09 | 1.08 to 1.1 | <0.0001 | 0.21 | 0.19 to 0.24 |
| DERA score | 0.98 | 0.98 to 0.99 | <0.0001 | -3.99 | -5.76 to -2.22 |
| Urban patient % | 0.89 | 0.89 to 0.90 | <0.0001 | -0.27 | -0.27 to -0.26 |
| Female patient % | 1.02 | 1.02 to 1.03 | <0.0001 | 0.06 | 0.05 to 0.06 |
| White patient % | 1.03 | 1.03 to 1.03 | <0.0001 | 0.07 | 0.07 to 0.08 |
| GP FTE | 1.12 | 1.12 to 1.13 | <0.0001 | 2.79 | 2.73 to 2.85 |
| log(list size) | 0.73 | 0.73 to 0.73 | <0.0001 | | |
| *Ease of contacting the GP via the NHS app* | | | | | |
| Virtual synchronous appointment % | 0.82 | 0.81 to 0.83 | <0.0001 | -0.47 | -0.50 to -0.45 |
| DERA score | 0.99 | 0.99 to 1.00 | 0.006 | -2.18 | -3.57 to -0.79 |
| Urban patient % | 0.89 | 0.89 to 0.9 | <0.0001 | -0.27 | -0.28 to -0.27 |
| Female patient % | 1.01 | 1.01 to 1.02 | <0.0001 | 0.04 | 0.03 to 0.04 |
| White patient % | 1.02 | 1.02 to 1.02 | <0.0001 | 0.05 | 0.04 to 0.05 |
| GP FTE | 1.10 | 1.10 to 1.10 | <0.0001 | 2.34 | 2.28 to 2.39 |
| log(list size) | 0.68 | 0.68 to 0.68 | <0.0001 | | |
| *Used online services to book appointments* | | | | | |
| Virtual synchronous appointment % | 1.43 | 1.42 to 1.44 | <0.0001 | 0.88 | 0.86 to 0.90 |
| DERA score | 0.99 | 0.99 to 0.99 | <0.0001 | -2.53 | -3.33 to -1.74 |
| Urban patient % | 0.99 | 0.99 to 0.99 | <0.0001 | -0.02 | -0.02 to -0.01 |
| Female patient % | 1.02 | 1.02 to 1.02 | <0.0001 | 0.05 | 0.04 to 0.05 |
| White patient % | 0.86 | 0.86 to 0.86 | <0.0001 | -0.38 | -0.38 to -0.37 |
| GP FTE | 1.03 | 1.03 to 1.03 | <0.0001 | 0.75 | 0.71 to 0.80 |
| log(list size) | 1.20 | 1.20 to 1.21 | <0.0001 | | |
| *Used online services to fill in forms* | | | | | |
| Virtual synchronous appointment % | 3.13 | 3.09 to 3.16 | <0.0001 | 2.19 | 2.12 to 2.26 |
| DERA score | 0.98 | 0.97 to 0.98 | <0.0001 | -4.44 | -5.61 to -3.28 |
| Urban patient % | 1.01 | 1.00 to 1.01 | <0.0001 | 0.01 | 0.01 to 0.02 |
| Female patient % | 1.07 | 1.07 to 1.08 | <0.0001 | 0.14 | 0.13 to 0.14 |
| White patient % | 1.01 | 1.00 to 1.01 | <0.0001 | 0.01 | 0.01 to 0.02 |
| GP FTE | 1.00 | 1.00 to 1.01 | <0.0001 | 0.09 | 0.04 to 0.13 |
| log(list size) | 1.44 | 1.43 to 1.44 | <0.0001 | | |

| Predictor | Odds Ratio | | | Change in y for a 10-unit increase in x | |
| --- | --- | --- | --- | --- | --- |
| | **β** | **95% CI** | ***P* value** | **Estimate** | **95% CI** |
| *Used online services to order repeat prescriptions* | | | | | |
| Virtual synchronous appointment % | 1.02 | 1.02 to 1.03 | <0.0001 | 0.05 | 0.04 to 0.07 |
| DERA score | 0.99 | 0.99 to 1.00 | 0.001 | -1.32 | -2.21 to -0.43 |
| Urban patient % | 1.00 | 1.00 to 1.00 | 0.064 | 0.00 | 0.00 to 0.00 |
| Female patient % | 1.08 | 1.08 to 1.08 | <0.0001 | 0.19 | 0.18 to 0.19 |
| White patient % | 1.28 | 1.28 to 1.28 | <0.0001 | 0.59 | 0.59 to 0.60 |
| GP FTE | 1.01 | 1.01 to 1.02 | <0.0001 | 0.36 | 0.33 to 0.38 |
| log(list size) | 1.03 | 1.02 to 1.03 | <0.0001 | | |
| *Used online services to access medical records* | | | | | |
| Virtual synchronous appointment % | 0.93 | 0.93 to 0.94 | <0.0001 | -0.14 | -0.15 to -0.13 |
| DERA score | 0.99 | 0.98 to 0.99 | <0.0001 | -2.97 | -3.52 to -2.43 |
| Urban patient % | 0.96 | 0.96 to 0.96 | <0.0001 | -0.08 | -0.08 to -0.08 |
| Female patient % | 1.06 | 1.05 to 1.06 | <0.0001 | 0.11 | 0.11 to 0.11 |
| White patient % | 1.08 | 1.08 to 1.09 | <0.0001 | 0.16 | 0.16 to 0.16 |
| GP FTE | 0.99 | 0.99 to 1.00 | <0.0001 | -0.11 | -0.14 to -0.09 |
| log(list size) | 1.08 | 1.08 to 1.08 | <0.0001 | | |
| *Used online services to register with a GP* | | | | | |
| Virtual synchronous appointment % | 0.93 | 0.92 to 0.94 | <0.0001 | -0.03 | -0.04 to -0.02 |
| DERA score | 0.98 | 0.98 to 0.99 | <0.0001 | -0.93 | -1.25 to -0.62 |
| Urban patient % | 1.00 | 1.00 to 1.00 | 0.730 | 0.00 | 0.00 to 0.00 |
| Female patient % | 0.95 | 0.95 to 0.95 | <0.0001 | -0.02 | -0.02 to -0.02 |
| White patient % | 0.71 | 0.71 to 0.71 | <0.0001 | -0.15 | -0.15 to -0.14 |
| GP FTE | 0.99 | 0.99 to 0.99 | <0.0001 | -0.05 | -0.07 to -0.04 |
| log(list size) | 1.04 | 1.04 to 1.05 | <0.0001 | | |
| *Used online services to check test results* | | | | | |
| Virtual synchronous appointment % | 1.02 | 1.02 to 1.03 | <0.0001 | 0.05 | 0.03 to 0.06 |
| DERA score | 0.99 | 0.99 to 0.99 | <0.0001 | -2.95 | -3.45 to -2.45 |
| Urban patient % | 0.96 | 0.96 to 0.96 | <0.0001 | -0.08 | -0.09 to -0.08 |
| Female patient % | 1.06 | 1.06 to 1.06 | <0.0001 | 0.13 | 0.12 to 0.13 |
| White patient % | 1.06 | 1.06 to 1.06 | <0.0001 | 0.14 | 0.13 to 0.14 |
| GP FTE | 0.99 | 0.99 to 0.99 | <0.0001 | -0.21 | -0.24 to -0.18 |
| log(list size) | 1.04 | 1.04 to 1.05 | <0.0001 | | |
| *Used online services to make administrative requests* | | | | | |
| Virtual synchronous appointment % | 1.59 | 1.58 to 1.61 | <0.0001 | 0.42 | 0.41 to 0.44 |
| DERA score | 0.99 | 0.99 to 1.00 | <0.0001 | -0.78 | -1.19 to -0.38 |
| Urban patient % | 1.04 | 1.04 to 1.04 | <0.0001 | 0.04 | 0.04 to 0.04 |
| Female patient % | 1.02 | 1.02 to 1.02 | <0.0001 | 0.02 | 0.02 to 0.02 |
| White patient % | 0.92 | 0.92 to 0.92 | <0.0001 | -0.07 | -0.08 to -0.07 |
| GP FTE | 0.98 | 0.97 to 0.98 | <0.0001 | -0.22 | -0.24 to -0.2 |
| log(list size) | 1.24 | 1.24 to 1.25 | <0.0001 | | |

| Predictor | Odds Ratio | | | Change in y for a 10-unit increase in x | |
|---|---|---|---|---|---|
| | **β** | **95% CI** | ***P* value** | **Estimate** | **95% CI** |
| *Have not used any of the listed online services* | | | | | |
| Virtual synchronous appointment % | 0.69 | 0.69 to 0.7 | <0.0001 | -0.63 | -0.64 to -0.61 |
| DERA score | 1.02 | 1.01 to 1.02 | <0.0001 | 2.63 | 2.08 to 3.19 |
| Urban patient % | 1.00 | 1.00 to 1.00 | 0.221 | 0.00 | 0.00 to 0.00 |
| Female patient % | 0.95 | 0.95 to 0.95 | <0.0001 | -0.09 | -0.09 to -0.09 |
| White patient % | 1.03 | 1.03 to 1.03 | <0.0001 | 0.05 | 0.05 to 0.06 |
| GP FTE | 0.99 | 0.99 to 0.99 | <0.0001 | -0.12 | -0.15 to -0.09 |
| log(list size) | 0.83 | 0.82 to 0.83 | <0.0001 | | |
| *Last contact with the GP was via the phone* | | | | | |
| Virtual synchronous appointment % | 0.49 | 0.48 to 0.49 | <0.0001 | -1.69 | -1.72 to -1.65 |
| DERA score | 1.01 | 1.01 to 1.02 | <0.0001 | 3.20 | 2.06 to 4.33 |
| Urban patient % | 1.00 | 1.00 to 1.00 | 0.011 | 0.01 | 0.00 to 0.01 |
| Female patient % | 1.00 | 1.00 to 1.00 | 0.062 | 0.01 | 0.00 to 0.01 |
| White patient % | 1.01 | 1.00 to 1.01 | <0.0001 | 0.02 | 0.01 to 0.03 |
| GP FTE | 0.97 | 0.97 to 0.97 | <0.0001 | -0.72 | -0.78 to -0.66 |
| log(list size) | 0.68 | 0.68 to 0.68 | <0.0001 | | |
| *Last contact with the GP was in-person* | | | | | |
| Virtual synchronous appointment % | 0.72 | 0.72 to 0.73 | <0.0001 | -0.39 | -0.4 to -0.37 |
| DERA score | 1.01 | 1.01 to 1.02 | <0.0001 | 1.62 | 1.17 to 2.06 |
| Urban patient % | 1.01 | 1.00 to 1.01 | <0.0001 | 0.01 | 0.00 to 0.01 |
| Female patient % | 0.92 | 0.92 to 0.92 | <0.0001 | -0.10 | -0.11 to -0.1 |
| White patient % | 0.98 | 0.98 to 0.98 | <0.0001 | -0.02 | -0.02 to -0.02 |
| GP FTE | 1.00 | 1.00 to 1.00 | 0.310 | -0.01 | -0.03 to 0.01 |
| log(list size) | 1.07 | 1.06 to 1.07 | <0.0001 | | |
| *Last contact with the GP was via the NHS app* | | | | | |
| Virtual synchronous appointment % | 1.51 | 1.49 to 1.53 | <0.0001 | 0.31 | 0.29 to 0.33 |
| DERA score | 0.98 | 0.98 to 0.99 | <0.0001 | -1.04 | -1.44 to -0.64 |
| Urban patient % | 0.96 | 0.96 to 0.97 | <0.0001 | -0.03 | -0.03 to -0.03 |
| Female patient % | 1.07 | 1.07 to 1.07 | <0.0001 | 0.05 | 0.05 to 0.05 |
| White patient % | 1.01 | 1.00 to 1.01 | <0.0001 | 0.00 | 0.00 to 0.01 |
| GP FTE | 1.01 | 1.01 to 1.01 | <0.0001 | 0.09 | 0.07 to 0.11 |
| log(list size) | 1.26 | 1.26 to 1.27 | <0.0001 | | |
| *Last contact with the GP was via the website* | | | | | |
| Virtual synchronous appointment % | 3.60 | 3.54 to 3.65 | <0.0001 | 1.83 | 1.73 to 1.93 |
| DERA score | 0.98 | 0.97 to 0.99 | <0.0001 | -3.32 | -4.38 to -2.25 |
| Urban patient % | 1.02 | 1.01 to 1.02 | <0.0001 | 0.02 | 0.02 to 0.03 |
| Female patient % | 1.10 | 1.09 to 1.10 | <0.0001 | 0.13 | 0.12 to 0.14 |
| White patient % | 1.03 | 1.03 to 1.04 | <0.0001 | 0.05 | 0.04 to 0.05 |
| GP FTE | 1.01 | 1.00 to 1.01 | <0.0001 | 0.10 | 0.06 to 0.15 |
| log(list size) | 1.65 | 1.64 to 1.66 | <0.0001 | | |

| **Predictor** | **Odds Ratio** | | | **Change in y for a 10-unit increase in x** | |
| --- | --- | --- | --- | --- | --- |
| | **β** | **95% CI** | ***P* value** | **Estimate** | **95% CI** |
| *Last contact with the GP was good* | | | | | |
| Virtual synchronous appointment percentage | 0.60 | 0.59 to 0.60 | <0.0001 | -0.95 | -0.98 to -0.92 |
| DERA score | 0.98 | 0.97 to 0.99 | <0.0001 | -4.02 | -5.28 to -2.76 |
| Urban patient % | 0.87 | 0.86 to 0.87 | <0.0001 | -0.27 | -0.27 to -0.26 |
| Female patient % | 1.01 | 1.01 to 1.02 | <0.0001 | 0.02 | 0.02 to 0.03 |
| White patient % | 1.08 | 1.08 to 1.08 | <0.0001 | 0.14 | 0.13 to 0.14 |
| GP FTE | 1.14 | 1.14 to 1.14 | <0.0001 | 2.40 | 2.32 to 2.47 |
| log(list size) | 0.59 | 0.59 to 0.59 | <0.0001 | | |
| *Overall good experience with their practice* | | | | | |
| Virtual synchronous appointment percentage | 0.59 | 0.58 to 0.59 | <0.0001 | -0.89 | -0.91 to -0.86 |
| DERA score | 0.98 | 0.98 to 0.99 | <0.0001 | -2.99 | -4.03 to -1.94 |
| Urban patient % | 0.86 | 0.86 to 0.86 | <0.0001 | -0.25 | -0.25 to -0.24 |
| Female patient % | 1.04 | 1.04 to 1.04 | <0.0001 | 0.06 | 0.06 to 0.07 |
| White patient % | 1.09 | 1.08 to 1.09 | <0.0001 | 0.14 | 0.13 to 0.14 |
| GP FTE | 1.15 | 1.15 to 1.16 | <0.0001 | 2.39 | 2.32 to 2.46 |
| log(list size) | 0.62 | 0.62 to 0.62 | <0.0001 | | |
| *Usually see their preferred healthcare professional* | | | | | |
| Virtual synchronous appointment percentage | 0.59 | 0.58 to 0.60 | <0.0001 | -1.26 | -1.29 to -1.23 |
| DERA score | 0.98 | 0.98 to 0.99 | <0.0001 | -4.15 | -6.07 to -2.22 |
| Urban patient % | 0.89 | 0.89 to 0.89 | <0.0001 | -0.28 | -0.28 to -0.27 |
| Female patient % | 0.97 | 0.96 to 0.97 | <0.0001 | -0.08 | -0.09 to -0.08 |
| White patient % | 1.06 | 1.06 to 1.07 | <0.0001 | 0.14 | 0.14 to 0.15 |
| GP FTE | 1.09 | 1.09 to 1.10 | <0.0001 | 2.13 | 2.07 to 2.19 |
| log(list size) | 0.57 | 0.57 to 0.57 | <0.0001 | | |

### Figures

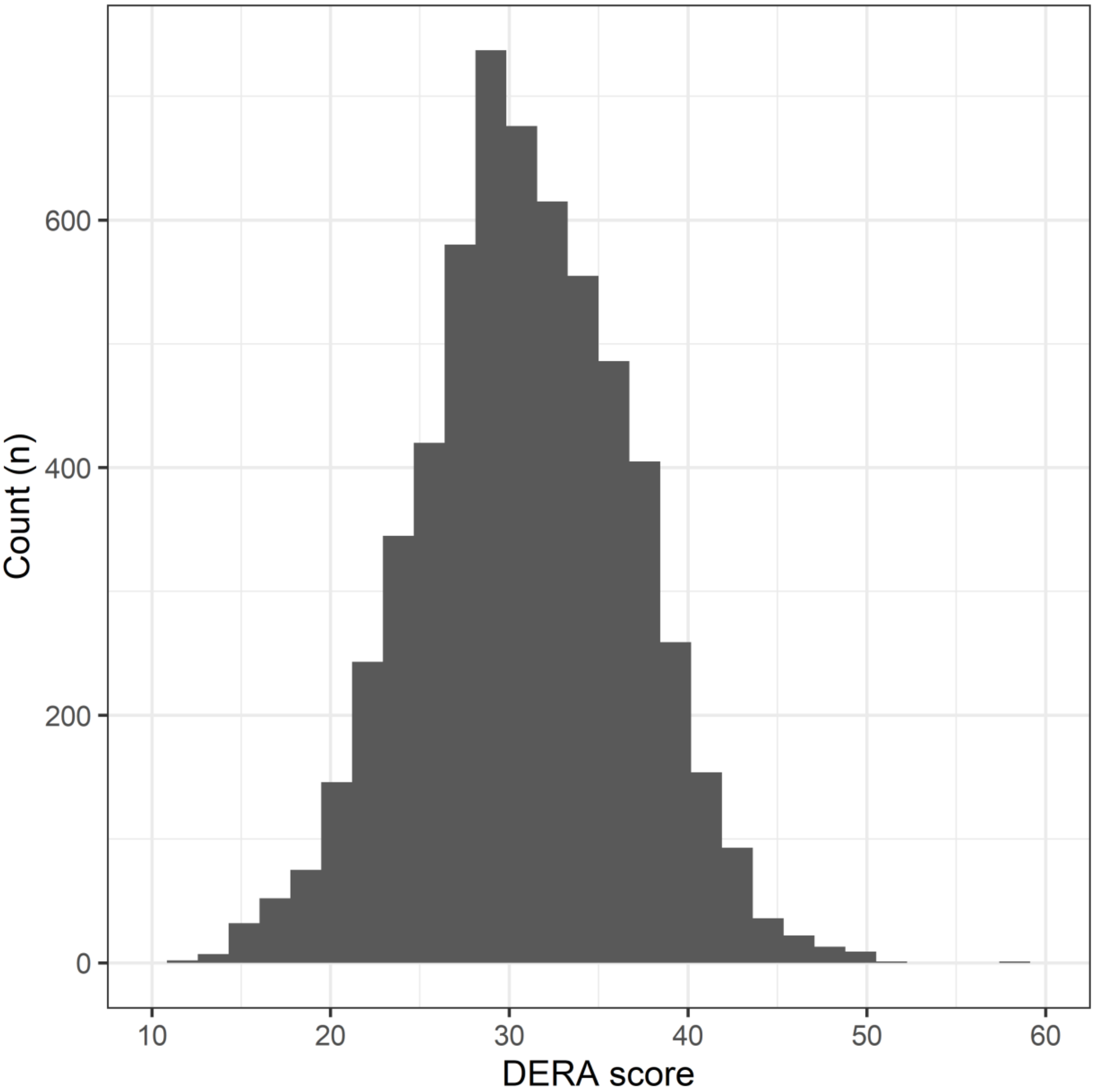


**Figure S1: Histogram of practice-level DERA scores.**

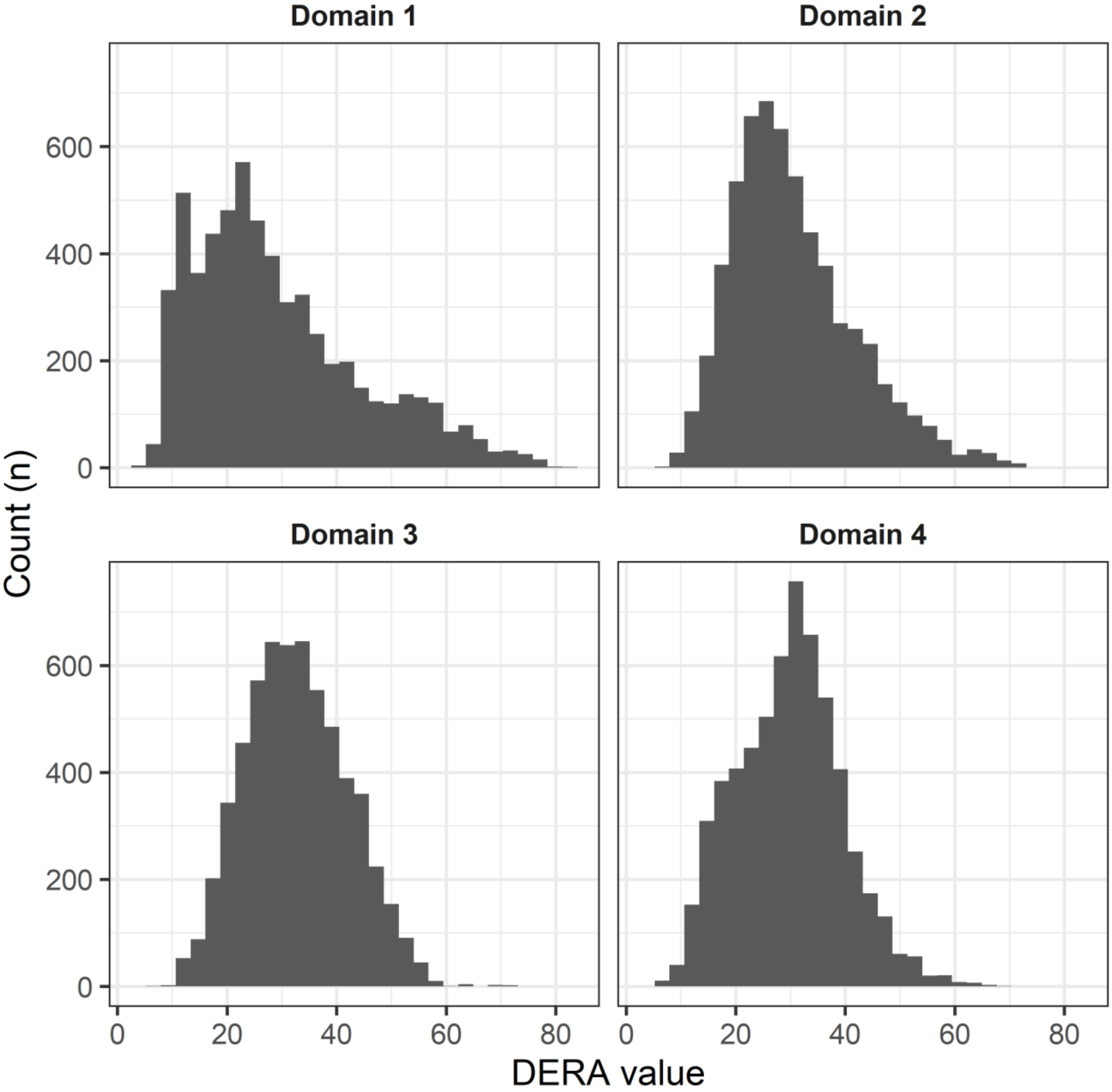


**Figure S2: Histogram of practice-level DERA scores for each of the four DERA sub-domains.**

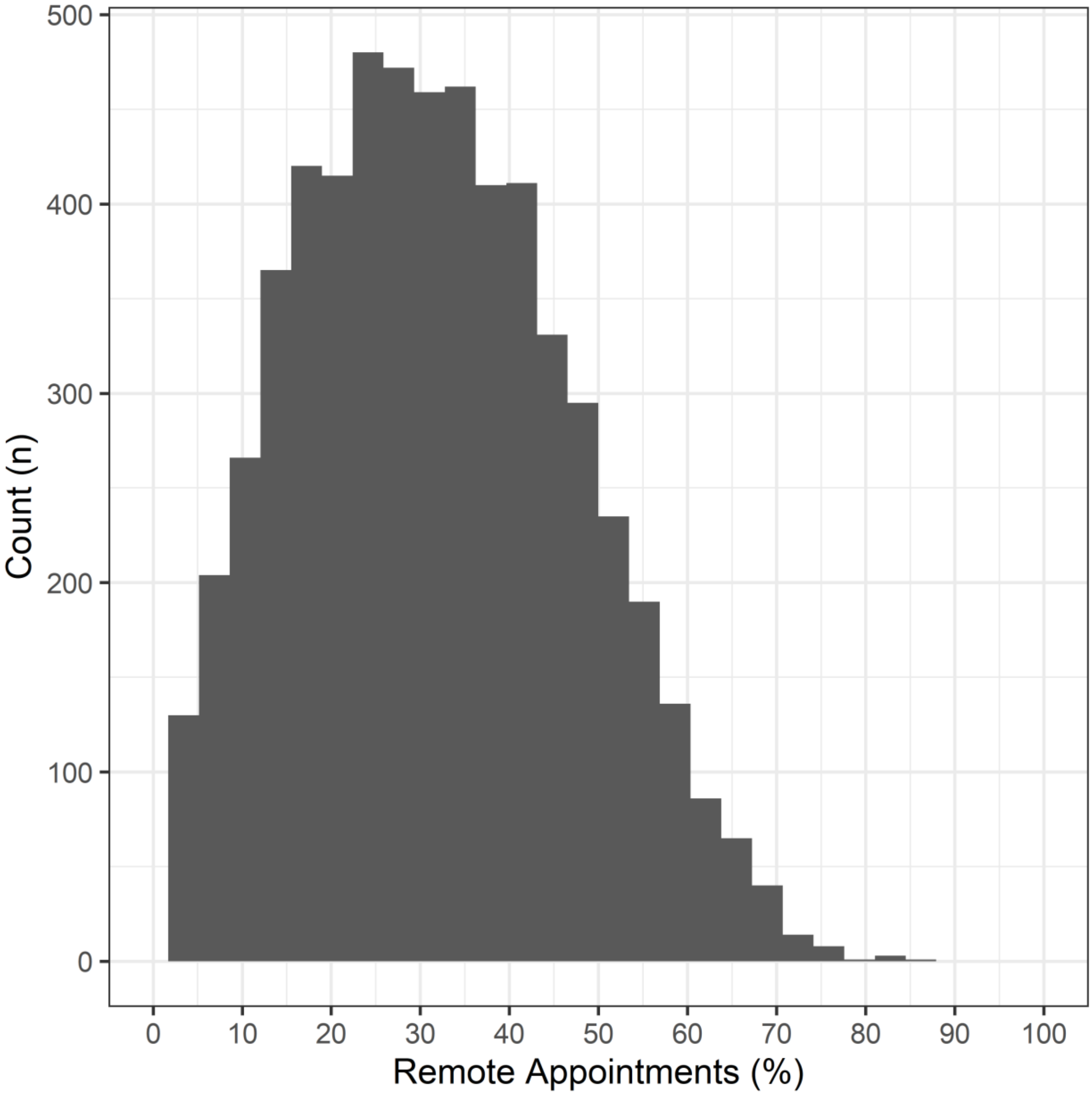


**Figure S3: Histogram of the percentage of synchronous attended appointments which occurred virtually (i.e., via telephone, video, or online means).**

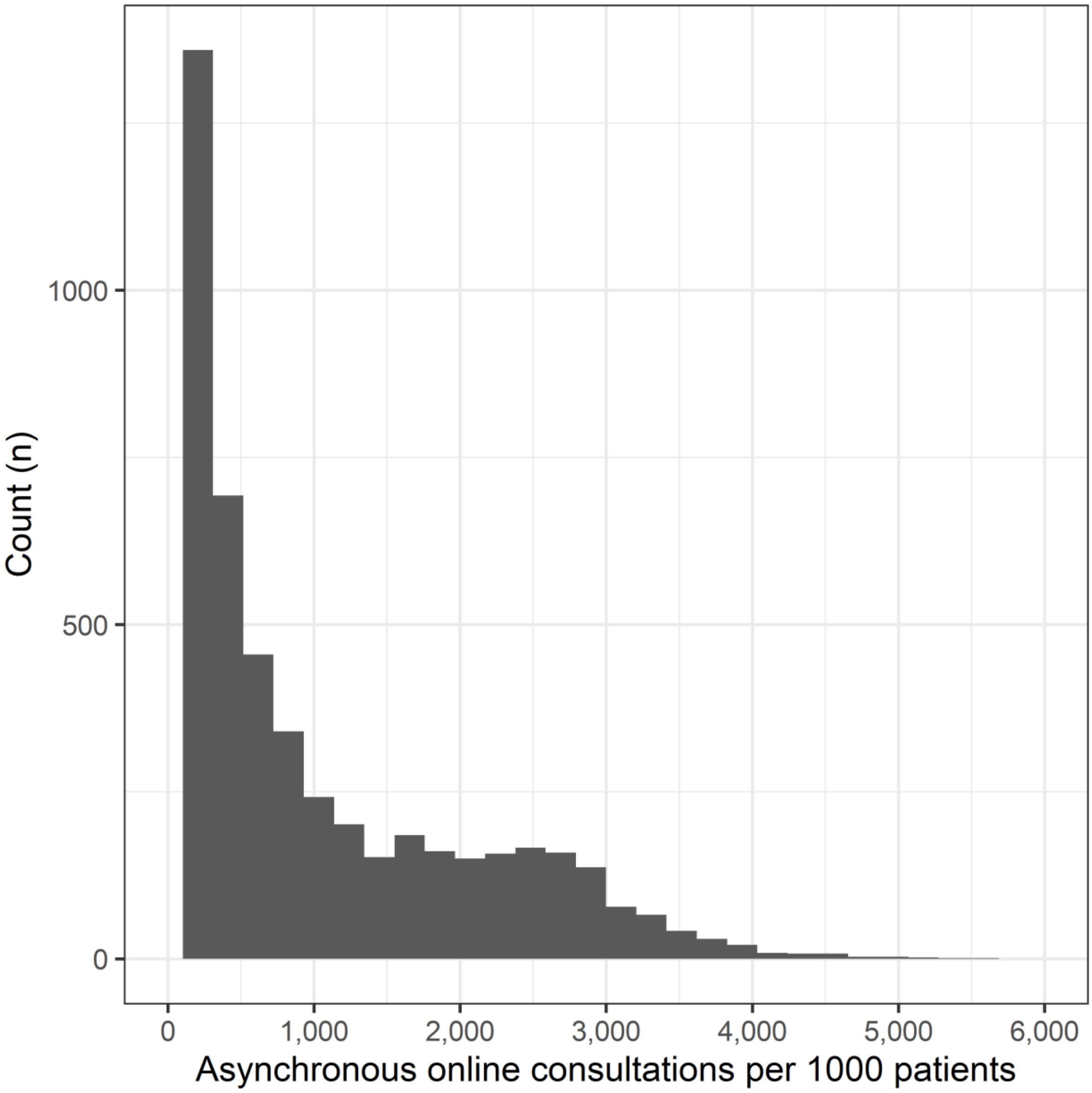


**Figure S4: Histogram of the number of asynchronous patient-initiated online consultations per 1000 registered patients.**

Includes data from 4,760 GP practices participating in the data collection and with 12 months of data in 2025.

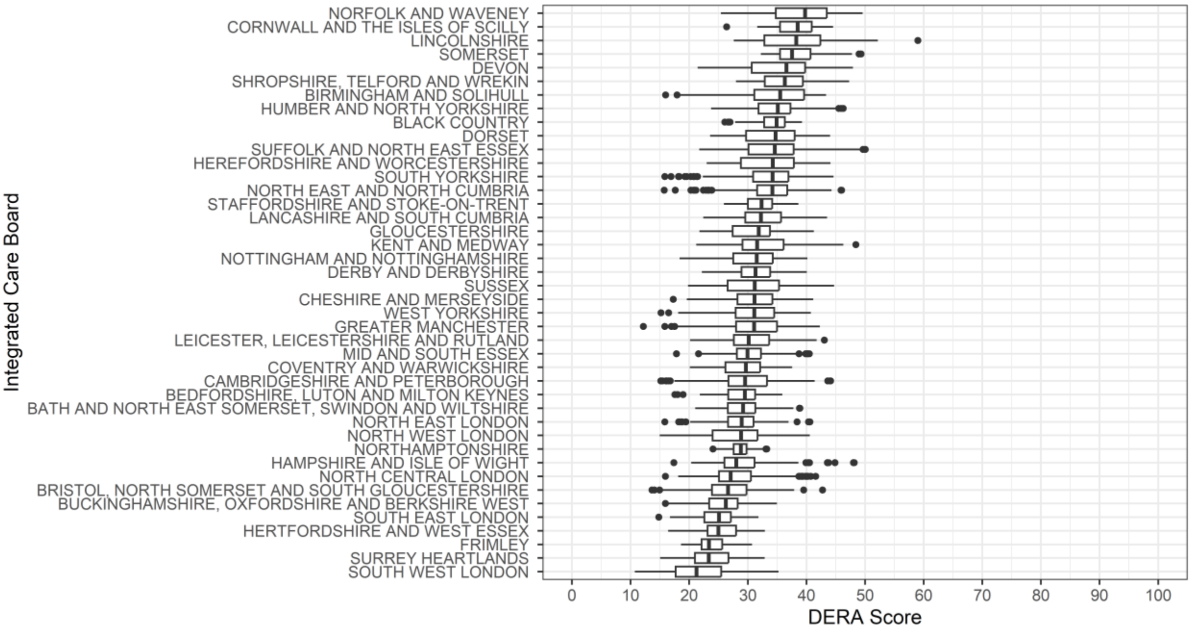


**Figure S5: Boxplots of overall DERA scores across practices in each Integrated Care Board in England.**

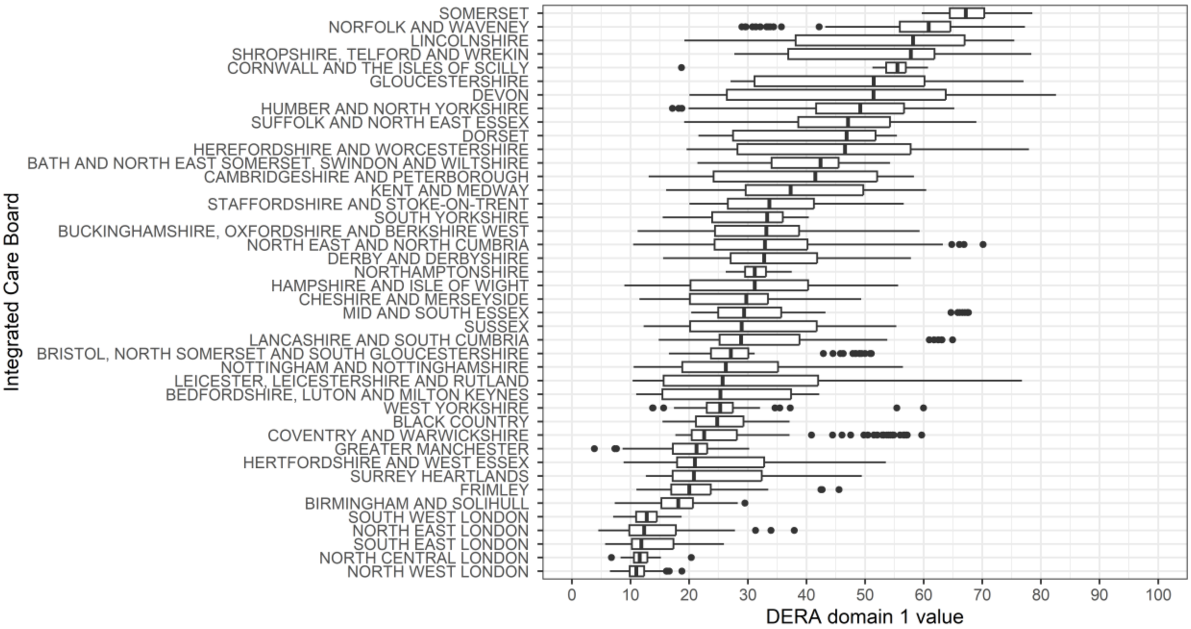


**Figure S6: Boxplots of DERA domain 1 scores across practices in each Integrated Care Board in England.**

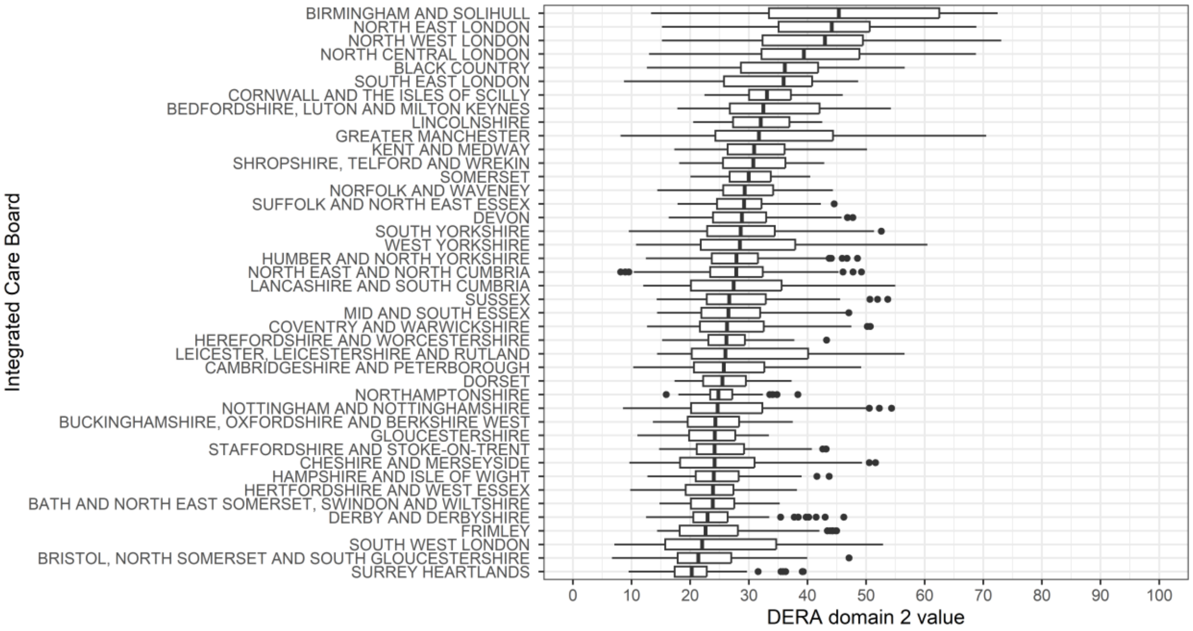


**Figure S7: Boxplots of DERA domain 2 scores across practices in each Integrated Care Board in England.**

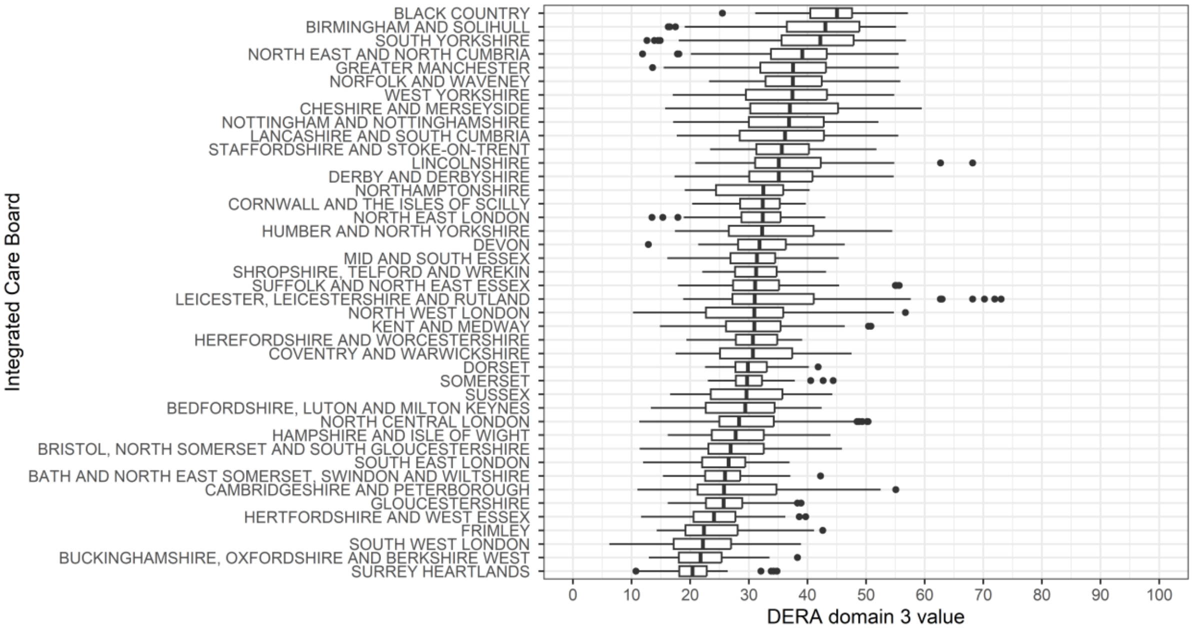


**Figure S8: Boxplots of DERA domain 3 scores across practices in each Integrated Care Board in England.**

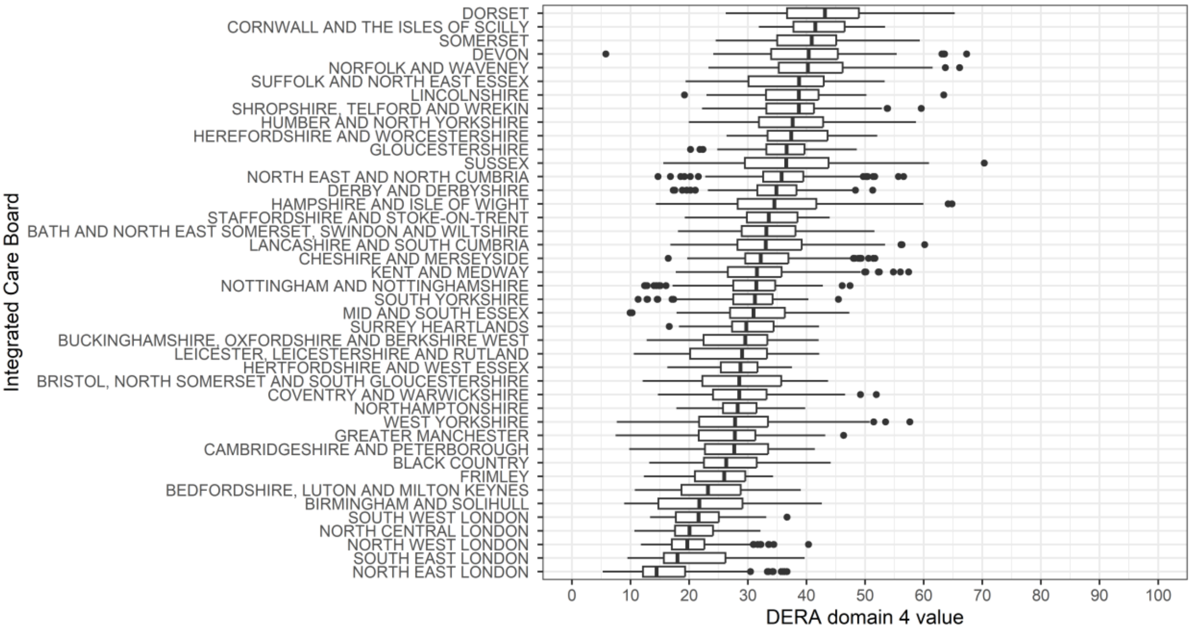


**Figure S9: Boxplots of DERA domain 4 scores across practices in each Integrated Care Board in England.**

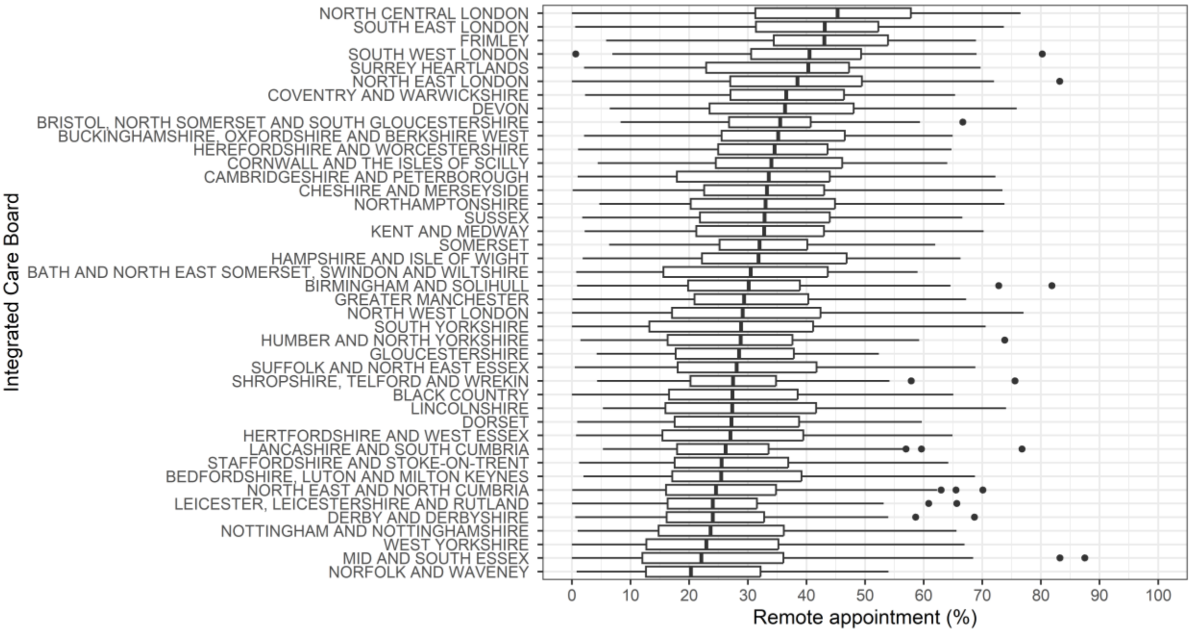


**Figure S10: Boxplots of the percentage of synchronous appointments which occurred virtually across practices in each Integrated Care Board in England.**

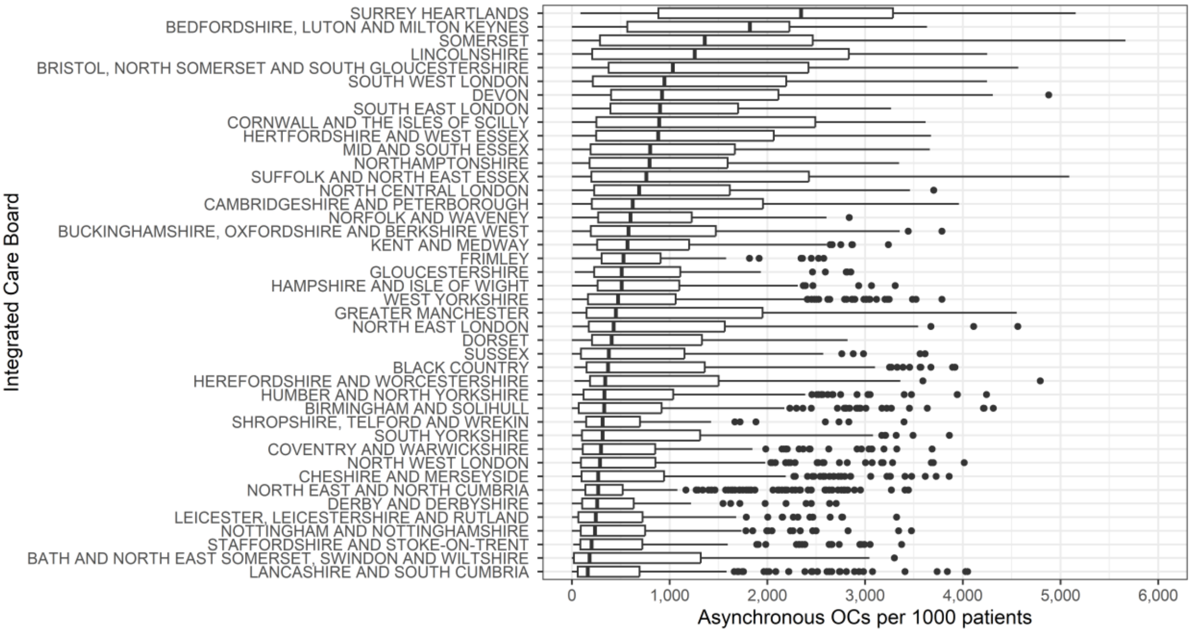


**Figure S11: Boxplots of asynchronous online consultation rates across practices in each Integrated Care Board in England.**

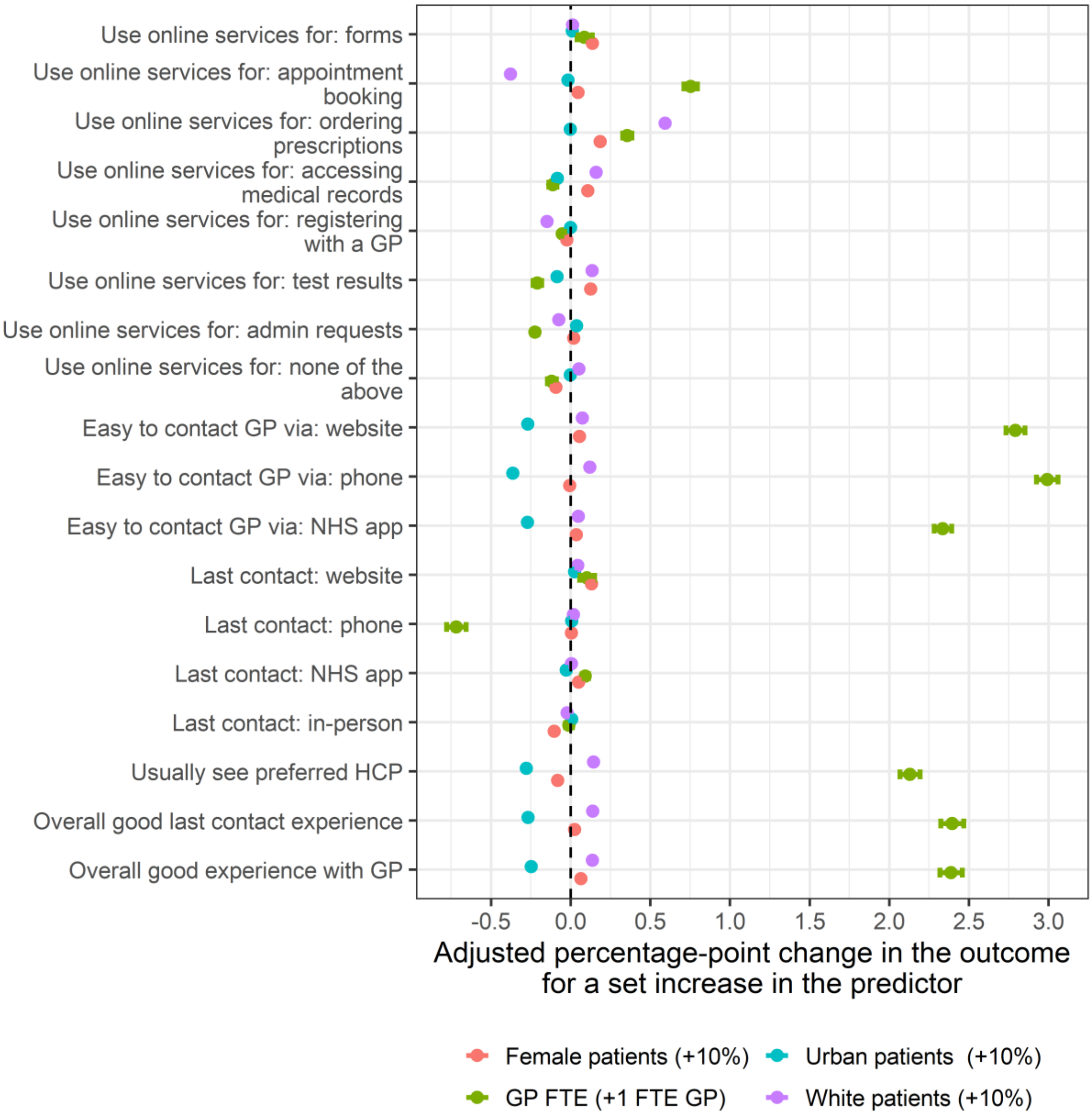


**Figure S12: Absolute change in GPPS item, and 95% CI, associated with an increase in practice female percentage, white percentage, urban score, and GP FTE number.**

GP FTE is shown for a 1-unit increase; all others are 10-unit increases. FTE = full-time equivalent; HCP = healthcare professional.
